# Thalamus-targeted temporal interference stimulation during wake elicits frontal gamma increases that track recognition memory performance in humans

**DOI:** 10.64898/2026.12.28.26371627

**Authors:** Simone Bruno, Beril Mat, Erin L. Schaeffer, Ido Haber, Zhiwei Fan, Sean P. Prahl, Mackenzie R. Wilcox, Emma Strainis, Tariq Alauddin, Richard F. Smith, Giulietta Vigueras-Borrego, Javeria Azam, Stephanie G. Jones, Larissa Albantakis, Chiara Cirelli, Giulio Tononi, Melanie Boly

**Author notes:** These authors share last authorship (Giulio Tononi, Melanie Boly). **Corresponding authors** Simone Bruno, University of Wisconsin-Madison, Madison, Wisconsin, Melanie Boly, University of Wisconsin-Madison, Madison, Wisconsin.

## Abstract

**Background:** The thalamus is a central node of the networks that sustain alertness, but it lies beyond the reach of conventional non-invasive brain stimulation. Transcranial temporal interference stimulation (tTIS) delivers two high-frequency carriers whose envelope, modulated at their difference frequency, can be directed to deep structures.

**Objective/Hypothesis:** Having previously shown that thalamic tTIS enhances sleep spindles, we asked whether the same montages engage the thalamus during wakefulness.

**Methods:** Eighteen healthy adults completed two sessions in counterbalanced order, blinded to condition. In one session the two 15 kHz carriers differed by 50 Hz (tTIS); in the other session, both carriers were identical (carrier-only). High-density EEG (256 channels) was recorded during stimulation, followed by a cognitive battery assessing vigilance, recognition memory and emotional reactivity.

**Results:** tTIS increased whole-scalp gamma power during stimulation (p=0.031). The increase persisted after stimulation ended (p=0.039) and was carried by a focal frontal cluster. The direct between-protocol comparison was significant after stimulation (p=0.011) and only approached significance during it (p=0.084). In the memory task, tTIS was associated with the normalization of the response criterion (p=0.0027), while discrimination improved selectively in participants with larger frontal gamma increases (p=0.0036).

**Conclusions:** Bilateral thalamic tTIS at a 50 Hz difference frequency during wakefulness was associated with EEG changes consistent with heightened arousal, with more balanced recognition decisions, and with discrimination gains that tracked the individual gamma response. These findings motivate further work on modulating alertness-dependent cognition when vigilance is compromised, for example by sleep loss, disorders of consciousness, or thalamic dysfunctions.

## 1. Introduction

The thalamus occupies a privileged position in the circuits that set the level of arousal and sustain alertness. Thalamocortical neurons and the reticular nucleus gate the flow of signals to cortex and their firing mode changes systematically across wakefulness, drowsiness and sleep [1]. Central thalamic deep brain stimulation raises arousal and vigilance performance in primates [2], a clear demonstration that thalamic activity drives alertness rather than merely correlating with it. In addition, lesion data and clinical deep brain stimulation studies point to thalamic activity as necessary for an alert state [3,4]. The arousal effects of thalamic stimulation are frequency- and state-dependent: optogenetic central thalamic stimulation in sleeping rats induced arousal at 40 and 100 Hz but not 10 Hz [5]; in anesthetized macaques 50 Hz stimulation of the central lateral thalamus restored arousal together with wake-like, gamma-range cortical interactions [6]. Optogenetic activation of the matrix cells of the ventromedial thalamus awakened mice from NREM sleep and from anesthesia, but not from REM sleep [7], and thalamocortical arousal circuits are under state-dependent hypothalamic inhibitory control [8]. This identifies the thalamus as a promising target when vigilance is degraded by sleep loss [9] or in disorders of consciousness [10].

Some thalamic nuclei are also nodes in memory networks. Damage to the extended hippocampal system, which includes the anterior thalamic nuclei, produces anterograde amnesia [11]. At retrieval, mediodorsal thalamic sites synchronize with frontal cortex at beta frequency more strongly for correctly recognized old items, and this early signal is followed by an increase of neocortical activity in the gamma range [12]. A thalamic intervention during wakefulness might therefore act on both alertness and memory retrieval.

The obstacle to thalamic stimulation to date has been non-invasive access. Transcranial magnetic and conventional transcranial electrical stimulation act predominantly on superficial cortex, since field strength falls steeply with depth [13,14]. Thalamic low-intensity focused ultrasound has been associated with behavioral improvements in chronic disorders of consciousness [15] and reduced arousal in healthy controls [16]. Focused ultrasound, however, cannot entrain neuronal activity at a frequency chosen in the range of endogenous neural rhythms in the way an oscillating electric field can, and its transcranial delivery requires complex hardware and conservative safety margins [17]. Temporal interference stimulation combines depth access with frequency-specific modulation: two kHz-range carriers applied through separate electrode pairs produce, where the electric fields overlap, an envelope oscillating at the difference frequency (Δf), to which neurons are thought to respond rather than to the kHz carriers [18]. By adjusting electrode locations and current ratios, the envelope can therefore be directed to a deep region with limited effects on the tissue the carriers cross [19].

The approach has been validated in humans: hippocampal tTIS at a 5 Hz difference frequency modulated hippocampal BOLD signal without a corresponding cortical effect and improved episodic memory accuracy [20], and theta-burst tTIS of the striatum increased target activity and motor learning [21]. Spindle-enhancement studies [22,23] and early open-label reports in disorders of consciousness [24,25] support feasibility and efficacy of tTIS targeting the thalamus. Across 20 published human studies (820 participants) adverse events were mainly limited to mild cutaneous sensations [26].

In our previous sleep study, we showed that bilateral thalamic tTIS with a 10 Hz difference frequency increased sigma power and integrated spindle activity. These results support effective thalamic engagement during sleep, but whether the same montages can modulate the waking state, where thalamocortical dynamics and behavioral readouts are entirely different, remained unknown.

Here we asked whether thalamic tTIS during wakefulness produces an electrophysiological signature of heightened arousal, measured as an increase in gamma-band power in the waking electroencephalography (EEG) spectrum, and whether it improves cognitive performance on a battery comprising an emotional picture-recognition task and a psychomotor vigilance task.

## 2. Methods

### 2.1 Participants

Data were collected during Phase II of the Rapid Eye Movement Restoration and Enhancement of Sleep-derived Trauma-adaptation (REM REST) clinical trial (NCT06547086). Participants were English-speaking, medically healthy adults aged 18-50 years with no neurological or sleep disorders (full eligibility criteria are available on ClinicalTrials.gov). All gave written informed consent. The study followed the Declaration of Helsinki and was approved by the Institutional Review Board of the University of Wisconsin-Madison.

### 2.2 Design

T1- and T2-weighted images were acquired in eligible participants and used for electrode-placement optimization (§2.3). Participants subsequently completed two stimulation sessions at least one week apart (15.5 ± 15.0 days), in counterbalanced order and blinded to protocol (Figure 1a). Each session comprised, in order: a wake stimulation block, the cognitive battery administration (§2.5), a daytime nap with sleep stimulation, a second wake stimulation, and a second administration of the cognitive battery. In the tTIS session the first wake block used a 1 Hz difference frequency, the nap used sigma-range difference frequencies in NREM (10 Hz and individual sigma peak+1 Hz) and 50 Hz in REM sleep, and the second wake block used the 50 Hz frequency. In the carrier-only session, participants received at every stage a Δf=0 Hz version of the corresponding protocol at matched carrier frequency and montage. The analyses reported here focus on the second wake stimulation block. Analyses of the first wake stimulation session and the nap are reported to assess their potential confounding effects (§2.6). The 13 participants with analyzable nap EEG recordings were also included in our previous spindle cohort [22]. The available data were insufficient to reliably compare the effects of REM stimulation (7 tTIS and 5 carrier-only). To account for potential confounding effects of REM stimulation, we then adjusted our models including a dummy variable indicating whether tTIS or carrier-only stimulation, respectively, was delivered during REM sleep.

**Figure 1.**
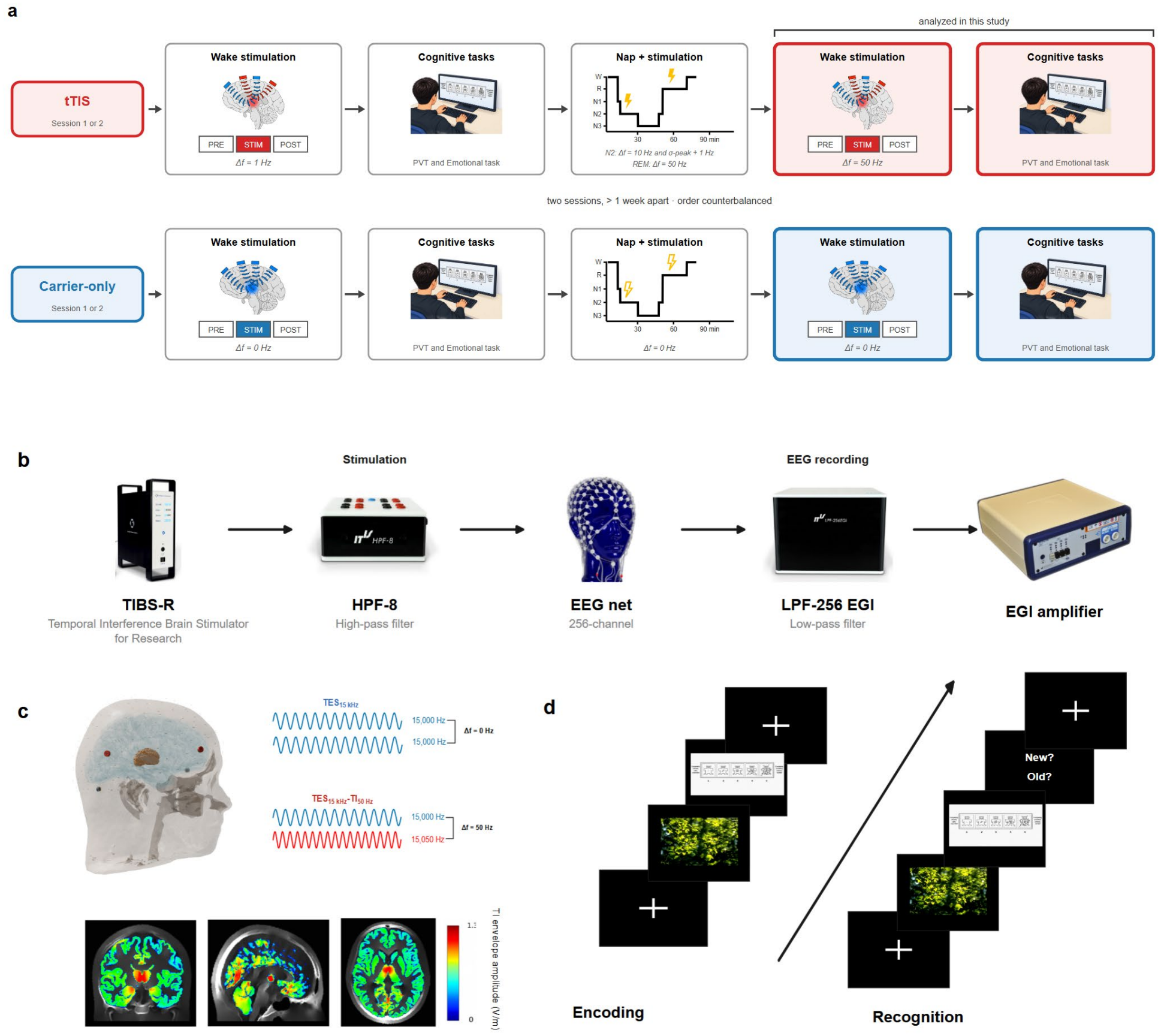
Experimental design, stimulation set-up and cognitive battery. **a,** Each participant completed two sessions separated by more than one week, in counterbalanced order. In the wake stimulation block analyzed here, on one session, the two 15 kHz carriers differed by 50 Hz, so that an envelope modulated at 50 Hz formed at the target (tTIS). On the other, both carriers were identical and the envelope was constant (carrier-only). Each session comprised, in order, a first wake stimulation block, the first administration of the cognitive battery (the psychomotor vigilance task and the emotional processing task), a daytime nap recorded with 256-channel high-density EEG and accompanied by stimulation, a second wake stimulation block (PRE, STIM, POST; 5 min each, beginning 15 min after awakening) and the second administration of the battery (§2.2). **b**, Stimulation and recording chain. Current from the TIBS-R source passes through an HPF-8 high-pass filter to the stimulating electrodes mounted in the EEG net, and the EEG signal returns through an LPF-256 low-pass filter to the EGI amplifier. Both filters are required for concurrent recording and stimulation. **c**, Upper left chart, bilateral thalamic electrode montage on the head, cortical surface and thalamus of a representative participant. Upper right chart, schematic representation of the two carrier waveforms delivered under each protocol. Lower chart, simulated temporal-interference envelope amplitude (TImax, V/m) in gray matter for a representative participant on coronal, sagittal and axial slices in MNI space; the peak lies along the midline and encompasses both thalami. **d,** Emotional processing task. Sixty images of the session’s 120-image set were shown at encoding, during the first administration of the cognitive battery, and all 120 (the 60 old images intermixed with 60 new ones) after the second wake stimulation block at retrieval, each followed by a nine-point arousal rating and, at retrieval, an old/new judgment. EEG, electroencephalography; EGI, Electrical Geodesics Inc.; HPF, high-pass filter; LPF, low-pass filter; MNI, Montreal Neurological Institute; PRE/STIM/POST, the three consecutive 5-min wake blocks; TES, transcranial electrical stimulation; TI, temporal interference; TIBS-R, TI Brain Stimulator for Research; tTIS, transcranial temporal interference stimulation; Δf, difference frequency.

Wake stimulation blocks consisted of three consecutive 5-min periods: PRE (no current), STIM and POST (no current). Throughout, participants sat quietly with eyes open listening to an audiobook, holding auditory input and task demand constant across blocks, protocols and sessions [27]. The second block began 15 min after awakening, within the window in which sleep inertia typically resolves [28]. This helped minimize sleep inertia differences across sessions, and placed the stimulation where an intervention that improves cognition has the most room to act.

### 2.3 Stimulation

Stimulation hardware and the concurrent-recording chain follow the procedure described in full previously [29]. Ceramic silver–silver chloride electrodes were seated in the EEG net in place of recording electrodes and driven by a TI Brain Stimulator for Research (TIBS-R v3.0, TI Solutions AG, Switzerland), with impedance kept at 4-6 kΩ. Two hardware filters were interposed between the stimulator and the EEG amplifier (both IT’IS Foundation, Zurich) to enable concurrent recording and stimulation. The HPF-8 high-pass filter (4th order, 250 Hz cutoff) on the stimulation path attenuates the low-frequency intermodulation products generated inside the current sources at the difference frequency, and the LPF-256 low-pass filter (7th order, 100 Hz cutoff) on the recording path removes the kHz carriers before they reach the amplifier (Figure 1b).

The two currents were delivered through separate bilateral electrode pairs (Figure 1c), using sinusoidal waveforms with 15-s ramps. Intensity was set individually at the highest level producing no scalp sensation (mean 6.8±1.1 mA zero-to-peak).

Electrode positions were optimized per participant from the T1- and T2-weighted MRI using the open-source TI-Toolbox [30] (Figure 1c). Across participants, the simulated envelope amplitude (TI_max_) in the thalamus was 1.40 ± 0.60 V/m. Focality was quantified as the ratio between the TI field at the target and in the rest of the gray matter. The median focality value was 1.06 ± 0.12, indicating that the modulated field was on average stronger at the target than elsewhere in the gray matter.

### 2.4 EEG acquisition and analysis

EEG was recorded with a 256-electrode Magstim Electrical Geodesics Inc. (EGI) system referenced to Cz, sampled at 500 Hz (Net Station v5.4.2). An optical trigger box marked stimulation onset and offset for offline block identification.

EEG was preprocessed with a custom MATLAB (R2024a) routine built on EEGLAB (v2024.1) functions. A zero-phase, forward-and-reverse finite impulse response band-pass filter (0.5-40 Hz) was applied. Bad channels, flagged by visual inspection of the time course and topography-based procedures, were removed together with the channels replaced by stimulating electrodes (48.5 ± 18 excluded per recording). Independent component analysis (AMICA v1.7) was run on the remaining channels (median 208, range 178-223), and ocular, cardiac and muscle components were rejected (141 ± 28 removed), retaining 28.3 ± 22.8% of total signal variance. User-independent, post hoc classification of the components (ICLabel [31]) confirmed that brain-labeled components accounted for a median of 90% of the variance of the retained signal, but only 0.3% of the variance of the excluded signal. Retained variance (22.8 ± 17.1% tTIS vs 30.6 ± 18.5% carrier-only), its brain-labeled share (88.7 ± 12.7% vs 90.0 ± 9.5%), and the brain-labeled share of the excluded variance (0.7 ± 2.0% vs 0.0 ± 0.5%), were comparable between conditions. Analyses were restricted to the central 185 scalp channels, excluding neck and face electrodes. Channels removed within this subset (20.5 ± 11) were reconstructed by spherical spline interpolation before average referencing.

EEG data were analyzable only if at least 120 s of artifact-free signal survived in each block. Power spectral density was computed by Welch’s method (6-s Hanning windows, 90% overlap) per participant, electrode and block, in five bands: delta 0.5-4, theta 4-8, alpha 8-12, beta 12-25 and gamma 25-40 Hz. Spectra are displayed as base-10 logarithmic power while all statistical tests used linear power (µV²/Hz).

### 2.5 Cognitive battery

Vigilant attention was measured with a 10-min psychomotor vigilance task. A visual stimulus appeared at random intervals and participants responded as quickly as possible. Valid trials had reaction times between 150 and 1,500 ms, with the first four trials of each run discarded. Reaction times below 150 ms were classified as anticipations and above 500 ms as major lapses [32].

The emotional processing task is a variant of a picture-based emotional memory and reactivity paradigm [33]. A pool of 360 images was arranged as three sets of 120, counterbalanced across participants and sessions. Within every set, the three valence categories (negative, neutral, positive) were equally represented, half high-arousal and half low-arousal within each category. Sixty images were shown during the first administration of the cognitive battery (fixation cross, image, nine-point arousal rating per trial); all 120 were shown during the second administration of the cognitive battery, the 60 old items intermixed with the 60 new ones (fixation cross, image, arousal rating and old/new judgment per trial). Three outcomes were derived: hit rate (old items endorsed as old), false-alarm rate (new items endorsed as old) and the change in arousal rating between encoding and retrieval for each image seen twice, indexing habituation of emotional reactivity.

### 2.6 Statistics

Descriptive statistics of numeric variables are reported as median ± interquartile range; of categorical variables, as frequency and percentage. For each band, protocol and contrast (STIM-PRE, POST-PRE, POST-STIM), the band-averaged power difference over the 185 retained channels was tested with a paired Wilcoxon signed-rank test. The per-subject changes (STIM-PRE, POST-PRE) were also contrasted between sessions with the same test. Per-electrode paired t statistics (gamma power within tTIS and carrier-only sessions: STIM-PRE, POST-PRE, POST-STIM; gamma power between sessions: POST-PRE) and Spearman rank correlations between band power (gamma during wake and sigma during sleep) and cognitive outcomes (hit rate, criterion c, d′) were corrected with a non-parametric cluster-mass permutation procedure (5,000 permutations) [34,35]. Nap architecture and the vigilance metrics of the two cognitive assessments were compared with paired Wilcoxon signed-rank tests. Trial-level outcomes were analyzed with generalized linear mixed-effects models: logistic for rates (hit rate, false alarm, major lapse, anticipation), linear for reaction time and arousal-rating change. Vigilance outcomes were modeled as outcome ∼ condition + trial + (1 | participant), and picture-task outcomes as outcome ∼ condition + valence + set + (1 | participant) + (1 | image). To separate discrimination from response bias, old/new responses were modeled with a probit mixed-effects model (signal-detection GLMM [36]) with item status coded +0.5 (old) and -0.5 (new), so that the condition main effect estimates the criterion shift and the item × condition interaction the change in sensitivity (d′). Model outcomes were controlled for a covariate battery including age, sex and nap duration. Results were also controlled for the following potential additional confounders: slow-wave sleep percentage during the previous nap, sleep stage at awakening (as a control for sleep inertia), stimulation intensity, indicator variables for tTIS and carrier-only REM-sleep stimulation during the nap and, for the vigilance outcomes, the participant’s own baseline at the first cognitive assessment (Supplementary Tables S3 and S4). To test whether the gamma response moderated performance, this model was extended with each participant’s session-specific, scalp-mean gamma change (STIM-PRE, POST-PRE) and its interactions with protocol, with the item × Δgamma × protocol term estimating the protocol difference in the gamma–d′ coupling. To map the coupling on the scalp, the models were refitted at every electrode. P values were corrected with the Benjamini-Hochberg false-discovery rate, which controls electrode-wise error without spatial assumptions. Cluster-mass permutation was not feasible for these maps, as it would have required refitting the trial-level mixed-effects model at every electrode for each of thousands of permutations. Age was mean-centered and the continuous covariates (nap duration, slow-wave sleep percentage, stimulation intensity) were z-scored before entering the models. The gamma change was fitted scaled by its standard deviation across participant × session values, with the gamma coefficients then converted back to linear power units. Analyses used MATLAB (R2025b) and R 4.6.0 with lme4 and lmerTest. All tests were two-tailed at α=0.05.

## 3. Results

### 3.1 Descriptive statistics

Of the 24 participants enrolled, six did not complete the behavioral assessment on at least one stimulation session (hardware malfunction, n=4; time constraints, n=2), leaving a final sample of 18 participants. Data from one additional participant were excluded from the EEG analyses because at least one stimulation block contained less than 120 s of artifact-free recording. Participants were young (age 22.5 ± 8 years) and evenly split by sex (full characteristics in Table 1). Ten participants received tTIS at the first session and eight received carrier-only first. Stimulation intensity matched between sessions in 10 of 18 participants, differing by 1 mA in 7 and by 2 mA in 1. Nap characteristics did not differ between the two sessions. The percentage of slow-wave sleep showed a trend toward lower values under tTIS (p=0.07; Supplementary Table S5) and was therefore included among the covariates tested in the adjustment battery (§2.6).

**Table 1.** Participant demographics. Age is presented as median ± interquartile range, while categorical variables are reported as n (%).

| **Characteristic** | **Value** |
|---|---|
| Age (years), median ± IQR | 22.5 ± 8 |
| Sex |  |
| Female | 9 (50%) |
| Male | 9 (50%) |
| Ethnicity |  |
| Non-Hispanic | 18 (100%) |
| Race |  |
| White or Caucasian | 15 (83.3%) |
| Asian | 2 (11.1%) |
| Asian and White or Caucasian | 1 (5.6%) |

### 3.2 Gamma band power increases during and after tTIS

Whole-scalp power spectra were compared between the 5-min blocks (PRE, STIM, POST) within each protocol (Figure 2, Table 2). During tTIS, gamma power increased (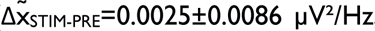, p=0.031) while alpha and beta decreased (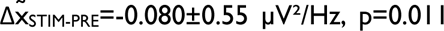 and -0.0022±0.039 µV²/Hz, p=0.044) (Table 2).

**Figure 2.**
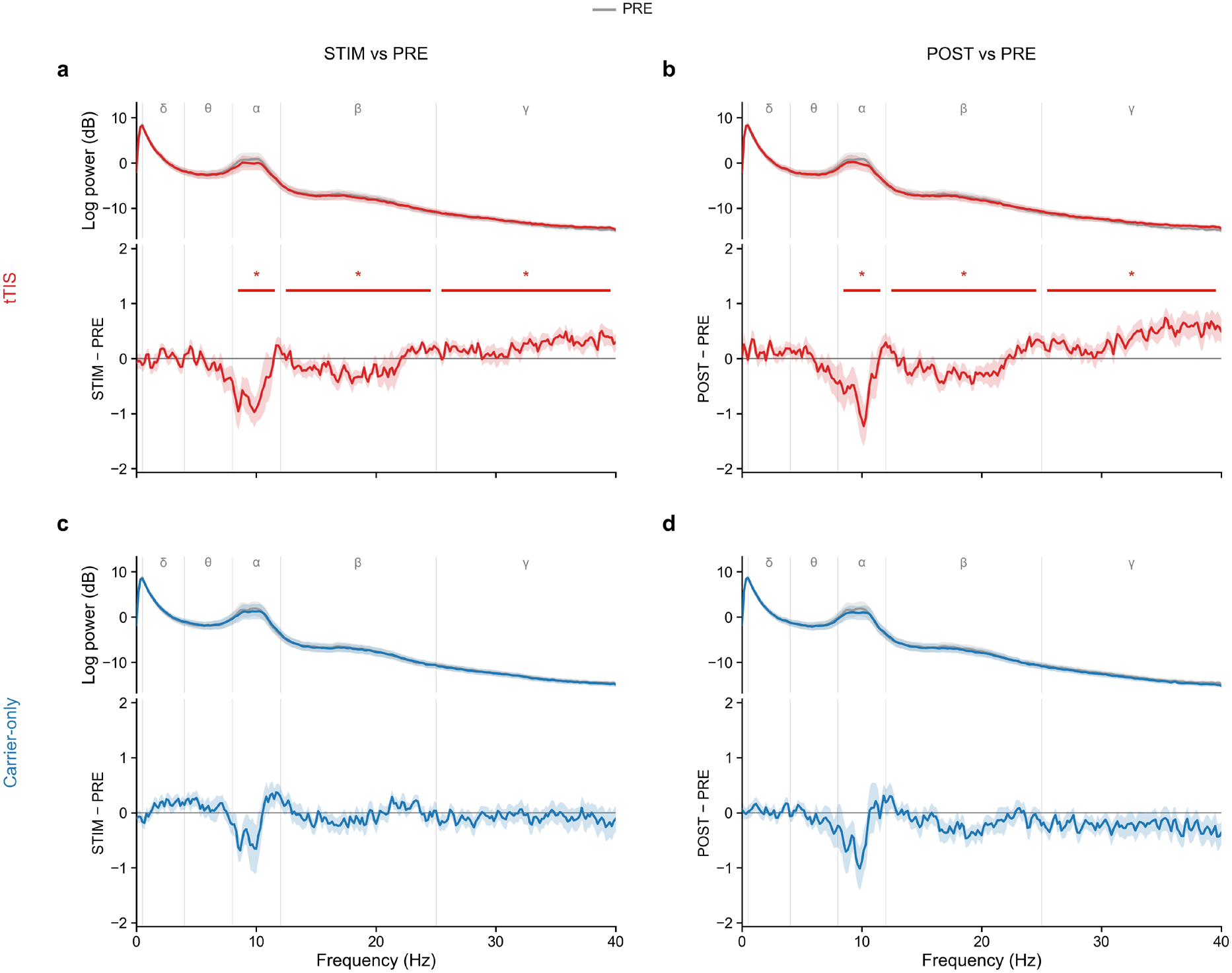
Whole-scalp power spectra during and after thalamic stimulation. Grand-average log power spectra (mean ± s.e.m.) averaged over the central 185 electrodes, with the paired within-subject difference beneath each. **a**, **b**, tTIS; **c**, **d**, carrier-only. **a**, **c** compare the stimulation block (STIM) with the preceding baseline (PRE); **b**, **d** compare the post-stimulation block (POST) with PRE. All blocks lasted 5 min. Red bars and asterisks on the difference axes mark bands in which the whole-band power change differed from zero (two-tailed Wilcoxon signed-rank, p<0.05). With tTIS, power changed in three of the five bands, moving in opposite directions: gamma power rose, while alpha and beta fell, both during stimulation (**a**) and in the five minutes after it ended (**b**), with delta and theta unchanged. Carrier-only stimulation had no effect in either contrast (**c**, **d**). s.e.m., standard error of the mean; PRE/STIM/POST, the three consecutive 5-min wake blocks; tTIS, transcranial temporal interference stimulation.

**Table 2.** Whole-scalp band-power change (µV²/Hz) during and after stimulation. Values are the median ± interquartile range of the within-subject difference in whole-scalp band power; p from a paired Wilcoxon signed-rank test.

|  | **tTIS** |  |  |  | **Carrier-only** |  |  |  |
| **Band** | **STIM-PRE** | **p** | **POST-PRE** | **p** | **STIM-PRE** | **p** | **POST-PRE** | **p** |
|---|---|---|---|---|---|---|---|---|
| delta | 0.00094 ± 0.27 | 0.46 | 0.080 ± 0.25 | 0.14 | 0.010 ± 0.31 | 0.87 | -0.010 ± 0.18 | 0.87 |
| theta | -0.0094 ± 0.061 | 0.41 | 0.0052 ± 0.084 | 0.98 | 0.0021 ± 0.11 | 0.94 | -0.0013 ± 0.17 | 0.38 |
| alpha | -0.080 ± 0.55 | 0.011* | -0.080 ± 0.78 | 0.011* | -0.030 ± 0.41 | 0.69 | -0.020 ± 0.93 | 0.15 |
| beta | -0.0022 ± 0.039 | 0.044* | -0.010 ± 0.030 | 0.015* | -0.0027 ± 0.027 | 0.36 | -0.0063 ± 0.038 | 0.10 |
| gamma | 0.0025 ± 0.0086 | 0.031* | 0.0039 ± 0.0067 | 0.039* | -0.0026 ± 0.014 | 0.36 | -0.00049 ± 0.012 | 0.29 |

Significance code: \* p<0.05

The pattern persisted after stimulation ended. Comparing POST with PRE, gamma remained elevated (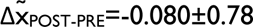 µV^2^/Hz, p=0.039) and alpha and beta depressed (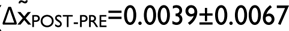 µV^2^/Hz, p=0.011 and -0.010±0.030 µV²/Hz, p=0.015) (Table 2). Comparing POST with STIM, none of the bands that had shifted during stimulation moved further (Supplementary Figure S1, Supplementary Table S1). Under the carrier-only protocol, no band reached significance in any contrast.

A direct between-protocol comparison confirmed the dissociation: gamma was the only band in which the protocols differed, significant at POST-PRE (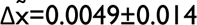 µV^2^/Hz, p=0.011) and approaching significance at STIM-PRE (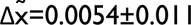 µV^2^/Hz, p=0.084; Supplementary Table S2).

### 3.3 The gamma increase is frontal, focal and associated with tTIS

Cluster-based permutation analysis was used to localize the power changes seen in the whole-scalp average (Figure 3). Under tTIS, the gamma increase was circumscribed to a frontal cluster of 41 electrodes during stimulation (p=0.0046) and 43 after it (p=0.0040). Under carrier-only, no electrode reached significance during stimulation, while afterwards 27 electrodes formed a negative occipital cluster (p=0.020). No cluster reached significance for POST-STIM under either protocol (Supplementary Figure S2). The between-protocol difference in the gamma change (tTIS minus carrier-only) showed two positive clusters at POST-PRE: a frontal one (14 electrodes, p=0.040) and a posterior one (41 electrodes, p=0.0064) (Supplementary Figure S7).

**Figure 3.**
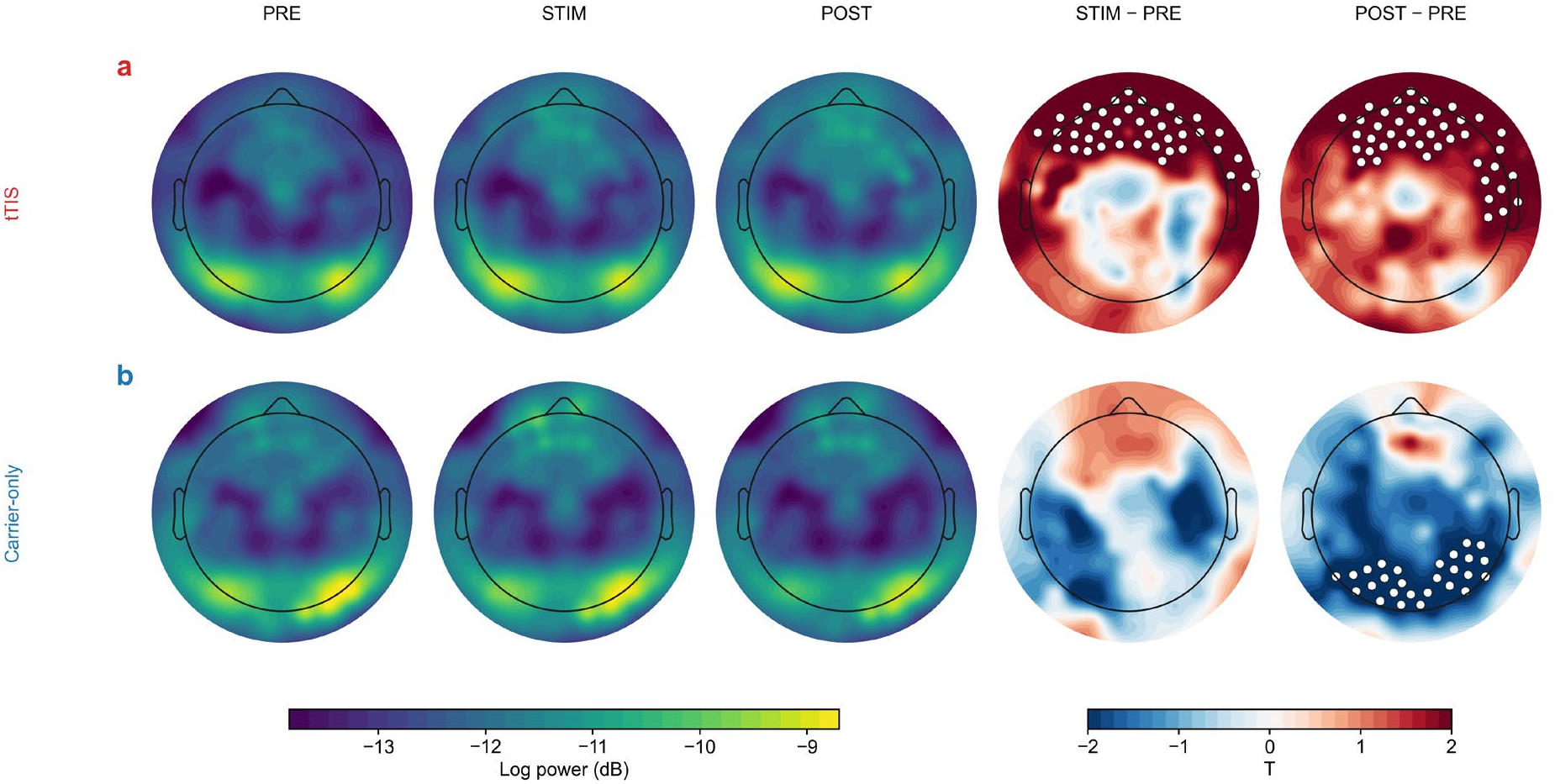
Gamma-band power during and after thalamic stimulation. **a**, tTIS; **b**, carrier-only. Columns, left to right: PRE, STIM and POST grand-average band power per electrode; then the per-electrode paired t statistic for STIM-PRE and POST-PRE. White discs mark electrodes belonging to a cluster surviving non-parametric single-threshold cluster correction (two-tailed, α=0.05, 5,000 permutations). Under tTIS the gamma increase was associated with a focal positive frontal cluster, of 41 electrodes during stimulation and 43 electrodes afterwards. Under carrier-only stimulation no electrode reached significance during stimulation, and afterwards 27 electrodes formed a negative occipital cluster. PRE/STIM/POST, the three consecutive 5-min wake blocks; tTIS, transcranial temporal interference stimulation.

### 3.4 Recognition hit rate was higher and the response criterion normalized under tTIS

Trial-level outcomes from both tasks were modeled with mixed-effects regression to identify predictors of cognitive performance.

Under tTIS the probability of a major vigilance lapse was lower (β=-0.46, p=0.026) and the probability of a recognition hit higher (β=0.40, p=0.0031; Figure 4a) than under carrier-only stimulation. No other outcome differed by protocol (Table 3; Supplementary Figure S3).

**Figure 4.**
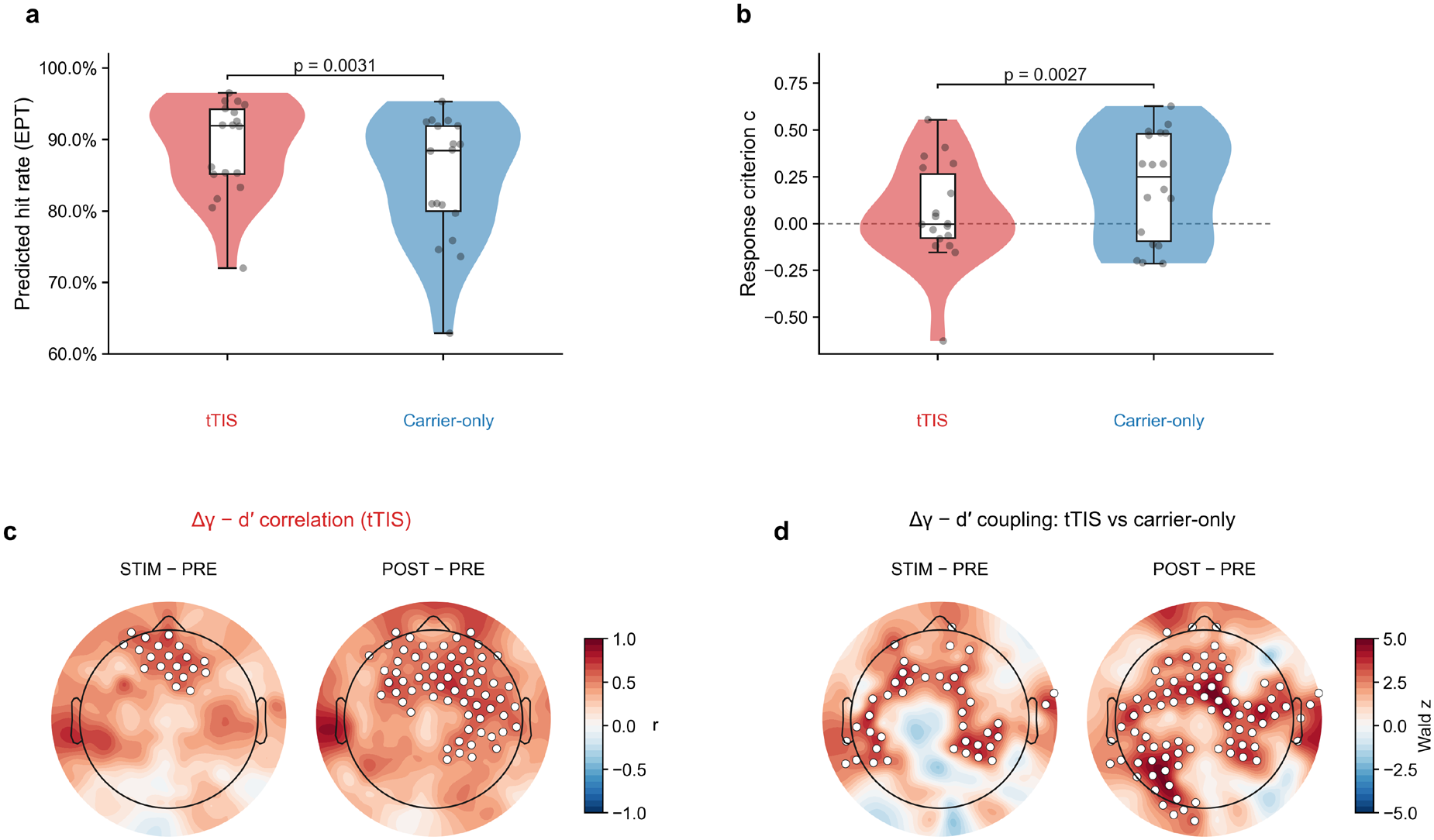
Recognition memory and its gamma correlates. **a**, Subject-level model-predicted hit rate in the emotional processing task by protocol (red, tTIS; blue, carrier-only), one point per participant, with violin and box (median and interquartile range); the p value is the condition fixed effect from the trial-level logistic model (Table 3). **b**, Response criterion c by protocol (subject-level signal-detection estimates), same display; the p value is the condition (criterion-shift) fixed effect from the trial-level signal-detection model (Table 4). **c**, Scalp topographies of the Spearman correlation between the gamma power change under tTIS and recognition sensitivity (d′), for STIM-PRE and POST-PRE. White discs mark electrodes belonging to a cluster surviving non-parametric cluster-mass permutation correction (two-tailed, α=0.05, 5,000 permutations; 20 and 66 electrodes, p=0.019 and 0.020). d, Protocol difference in the gamma–d′ coupling: Wald z of the item × Δγ × protocol interaction from the per-electrode signal-detection models, STIM-PRE and POST-PRE. White discs mark electrodes significant after Benjamini-Hochberg false-discovery-rate correction across the 185 electrodes (q<0.05; 43 and 86 electrodes). All significant coefficients are positive. Δγ, scalp-mean gamma power change; FDR, false discovery rate; PRE/STIM/POST, the three consecutive 5-min wake blocks; tTIS, transcranial temporal interference stimulation.

**Table 3.** Mixed-effects models of psychomotor vigilance and emotional picture task performance at the second cognitive assessment. Response Time and Valence are linear mixed models (ms); Major Lapses, Anticipations, Hit Rate and False Alarm are logistic mixed models. All include a random intercept for participant; the picture-task models additionally include a random intercept for image. Condition is coded tTIS vs. carrier-only (carrier-only = reference), so a positive coefficient denotes a higher level under tTIS. Negative stimuli and Set1 are the reference levels for the valence and set variables, respectively.

| Psychomotor vigilance task |  |  |  |  |  |  |  |  |  |
|  | **Response Time** |  |  | **Major Lapses** |  |  | **Anticipations** |  |  |
|  | **β** | **St.E.** | **p** | **β** | **St.E.** | **p** | **β** | **St.E.** | **p** |
|---|---|---|---|---|---|---|---|---|---|
| Intercept | 339.22 | 5.13 | < 0.00010*** | -4.040 | 0.36 | < 0.00010*** | -3.71 | 0.30 | < 0.00010*** |
| Condition | 1.10 | 1.50 | 0.47 | -0.46 | 0.21 | 0.026* | -0.27 | 0.24 | 0.25 |
| Trial | 0.18 | 0.030 | < 0.00010*** | 0.0056 | 0.0037 | 0.13 | -0.0021 | 0.0043 | 0.62 |
| **Emotional processing task** |  |  |  |  |  |  |  |  |  |
|  | **Valence (Change)** |  |  | **Hit Rate** |  |  | **False Alarm** |  |  |
|  | β | St.E. | p | β | St.E. | p | β | St.E. | p |
| Intercept | -0.49 | 0.10 | < 0.0001*** | 2.49 | 0.29 | < 0.00010*** | -3.12 | 0.37 | < 0.0001*** |
| Condition | -0.040 | 0.050 | 0.44 | 0.40 | 0.14 | 0.0031** | 0.24 | 0.17 | 0.17 |
| Neutral | 0.080 | 0.080 | 0.31 | -0.46 | 0.21 | 0.032* | -0.26 | 0.33 | 0.42 |
| Positive | 0.18 | 0.080 | 0.018* | -0.70 | 0.21 | 0.00091*** | -0.14 | 0.32 | 0.66 |
| Set2 | 0.30 | 0.080 | 0.00039*** | -0.09 | 0.24 | 0.71 | 0.26 | 0.35 | 0.45 |
| Set3 | 0.26 | 0.090 | 0.0045** | -0.10 | 0.24 | 0.67 | -0.17 | 0.36 | 0.64 |

Significance code: \* p<0.05; \*\* p<0.01; \*\*\* p<0.001

**Table 4.** Signal-detection mixed-effects models of recognition responses, with random intercepts for participant and image. The first column set is the main model (§2.6); the second and third extend it with the scalp-mean gamma change (Δγ, µV²/Hz) for STIM-PRE and POST-PRE and its interactions with item status and protocol (§3.5). Carrier-only, negative valence and Set1 are the reference levels.

|  | **Signal-detection model** |  |  | **Δγ model, STIM-PRE** |  |  | **Δγ model, POST-PRE** |  |  |
| Term | **β** | **SE** | **p** | **β** | **SE** | **p** | **β** | **SE** | **p** |
|---|---|---|---|---|---|---|---|---|---|
| Intercept | -0.091 | 0.11 | 0.42 | -0.048 | 0.11 | 0.66 | -0.024 | 0.11 | 0.83 |
| Item status (old vs. new) | 2.82 | 0.11 | < 0.0001*** | 2.97 | 0.12 | < 0.0001*** | 2.97 | 0.12 | < 0.0001*** |
| Condition (criterion shift) | 0.18 | 0.058 | 0.0027** | 0.073 | 0.070 | 0.30 | 0.076 | 0.075 | 0.31 |
| Neutral | -0.17 | 0.095 | 0.072 | -0.20 | 0.099 | 0.042* | -0.21 | 0.10 | 0.039* |
| Positive | -0.23 | 0.094 | 0.016* | -0.25 | 0.098 | 0.012* | -0.25 | 0.10 | 0.011* |
| Set2 | 0.012 | 0.10 | 0.91 | 0.14 | 0.11 | 0.20 | 0.11 | 0.11 | 0.31 |
| Set3 | -0.090 | 0.11 | 0.40 | -0.069 | 0.11 | 0.53 | -0.064 | 0.11 | 0.57 |
| Item status × Condition (d′ change) | 0.082 | 0.12 | 0.48 | -0.27 | 0.13 | 0.037* | -0.32 | 0.13 | 0.017* |
| Δγ |  |  |  | 11.00 | 3.97 | 0.0054** | 8.61 | 4.33 | 0.047* |
| Δγ × Condition |  |  |  | -1.92 | 10.20 | 0.85 | -7.010 | 7.84 | 0.37 |
| Item status × Δγ |  |  |  | 12.70 | 5.91 | 0.031* | 8.090 | 6.57 | 0.22 |
| Item status × Δγ × Condition (d′ coupling) |  |  |  | 49.00 | 16.80 | 0.0036** | 33.50 | 11.60 | 0.0038** |

Significance code: \* p<0.05; \*\* p<0.01; \*\*\* p<0.001

The two effects behaved differently under adjustment. The hit-rate effect was unchanged in every further covariate specification (β=0.37-0.52, p≤0.019; Supplementary Table S4). The lapse effect did not survive the adjustment for individual lapse probability during the first cognitive evaluation (β=-0.28, p=0.21), with the lapse probability itself being the strongest predictor (β=9.83, p=0.001; Supplementary Table S3). Consistently, vigilance improved comparably from the first to the second cognitive assessment under both protocols (Supplementary Figure S6; Supplementary Table S6), indicating that differences in lapse rate tracked individual propensity on a given day rather than a stimulation effect.

Reaction time also lengthened over the session, while hit rate was highest for negative images. The arousal-rating change was higher for positive compared to negative stimuli and lower for Set1 compared to Set2 and Set3 (Table 3).

To separate discrimination from response bias, recognition responses were modeled in a signal-detection framework (§2.6; Table 4). tTIS shifted the response criterion (β=0.18, p=0.0027). In particular, under carrier-only stimulation participants tended to respond “new” (c=0.20), and tTIS moved the criterion toward neutrality (c=0.05; Figure 4b). Two additional terms were significant in this model: the item-status term, which indicates that participants were able to differentiate old from new images above chance; and the positive-valence term, indicating that positive images were endorsed as “old” less often than negative ones regardless of their actual status (Table 4). The shift was robust across all covariate specifications (Supplementary Table S4).

### 3.5 The gamma response tracks recognition performance

We first asked whether, within each session, the gamma change predicted recognition (Figure 4c; Supplementary Figure S4). Under tTIS, the gamma change correlated positively with hit rate at STIM-PRE (28 electrodes, mean ρ=0.60, p=0.021) and with d′ at both STIM-PRE and POST-PRE (mean ρ=0.58 in both contrasts; 20 and 66 electrodes; Figure 4c). The within-session gamma-hit rate association was not confined to tTIS: under carrier-only stimulation the gamma change also correlated positively with hit rate (82 and 49 electrodes at STIM-PRE and POST-PRE, mean ρ=0.57 and 0.56, p=0.0094 and 0.013). In an exploratory, descriptive stratification by valence, the coupling under tTIS was carried by neutral and positive images, with no cluster for negative images, whereas under carrier-only stimulation it was driven by negative images (Supplementary Figure S4). No significant correlations between gamma power and d′ emerged in the carrier-only condition. No significant correlation emerged with criterion c in either session.

Between sessions, discrimination improved selectively in participants whose gamma responded to stimulation: extending the signal-detection model with each participant’s scalp-mean gamma change and its interactions with protocol (§2.6), the gamma–d′ coupling was stronger under tTIS at STIM-PRE (β=49.0, p=0.0036) and POST-PRE (β=33.5, p=0.0038) (Table 4). Refitted at every electrode, the interaction survived false-discovery-rate correction at 43 (STIM-PRE, mean β=55.0, mean q=0.018) and 86 (POST-PRE, mean β=40.5 µV²/Hz, mean q=0.012) electrodes with positive coefficients over frontocentral regions including the frontal cluster of gamma power increase (Figure 4d). No protocol-specific coupling emerged for hit rate or criterion c.

The other significant terms of the extended models confirm a weaker, protocol-independent association between gamma and memory underlying the tTIS-specific coupling (Table 4). The gamma change itself predicted a higher endorsement rate irrespective of protocol (STIM-PRE: β=11.0, p=0.0054; POST-PRE: β=8.61, p=0.047). The item status × Δgamma term estimates the gamma-d′ coupling at the carrier-only reference level and was significant at STIM-PRE (β=12.7, p=0.031). The valence effects of the main model persisted, with neutral and positive images endorsed as old less often than negative ones.

### 3.6 tTIS effect is likely not attributable to preceding stimulation or to muscular and ocular artifacts

Because participants were also stimulated before and during the preceding nap, we aimed at testing whether the session differences could have originated there rather than from the 50 Hz wake stimulation. The first wake stimulation block (Δf=1 Hz) showed no protocol-specific EEG effect in any band (Supplementary Table S7), suggesting that stimulation was unlikely to have induced meaningful behavioral effects that could confound the outcomes of interest. During the nap, the NREM sigma power increase during the stimulation showed no detectable relationship with subsequent recognition (Supplementary Figure S5). Adjusting for REM-sleep stimulation indicators left the hit rate, the criterion shift and the d′-gamma coupling intact (Supplementary Table S4), whereas the lapse effect did not survive (Supplementary Table S3).

Chin EMG gamma power and blink rate were unchanged under either protocol, and saccade rate decreased rather than increased under tTIS (Supplementary Figure S8). The frontal gamma clusters also survived a band-edge control restricting gamma to 25-35 Hz (35 and 24 electrodes, corrected p=0.0070 and 0.012; Supplementary Figure S9), further arguing against muscular or ocular contamination of the EEG as the source of the increase in gamma power.

## 4. Discussion

Bilateral thalamic tTIS delivered during wakefulness with a 50 Hz difference frequency increased gamma-band power over a focal frontal cluster, and the increase outlasted the stimulation. Under the carrier-only condition, gamma did not increase during the stimulation and decreased after the stimulation over a cluster of occipital electrodes. At the session level, tTIS increased the recognition hit rate and normalized the response criterion, whereas the gamma increase was specifically associated with better discrimination. These findings match the physiological response expected from 50 Hz stimulation of the thalamus, i.e., the intended target.

Gamma-range activity is closely tied to thalamic activity and cognition: thalamocortical fast oscillations are defined at 20-40 Hz [37,38], centromedian field potentials show gamma at 30-40 Hz [39], and gamma frequency tracks retrieval [40,41], recognition [42] and attention [43]. While scalp gamma can be contaminated by electromyographic activity [44,45], we believe that thalamic engagement remains the most plausible source of the frontal gamma increase. First, the same tTIS setup was associated with enhanced sleep spindles during sleep in a partially overlapping cohort [22], supporting its ability to evoke thalamus-associated activity. Second, a thalamic route to frontal gamma exists: transcranial magnetic stimulation probing of frontal corticothalamic modules reveals a natural oscillation in the high beta/gamma band [46] attenuated in schizophrenia, a condition marked by thalamocortical circuit dysfunction [47]. Third, muscle and ocular readouts argue against contamination: chin EMG gamma and blink rate were unchanged, saccade rate decreased rather than increased, and the frontal clusters survived a 25-35 Hz band-edge control (§3.6; Supplementary Figures S8 and S9). Preprocessing specifically addressed muscle contamination by combining rejection of peripheral and bad channels, removal of affected segments and removal of residual muscle components. Stimulation artifact is also unlikely the source of the observed change in power: any electrical residue at the envelope frequency would be confined to a narrow spectral line at 50 Hz [48], above the 25-40 Hz band, and would vanish at current offset, whereas the gamma elevation persisted. However, scalp EEG cannot establish whether the increase in gamma activity directly involved the thalamus, and further research should confirm it using techniques that read out deep structures directly, such as intracranial recordings or fMRI [49,50].

Stimulation-induced increases in gamma power were significantly correlated with recognition hit rate across a cluster of frontal electrodes overlapping with the region that exhibited stimulation-related gamma enhancement. In the signal-detection analysis the coupling between the gamma change and d′ was specifically stronger under tTIS both during and after the stimulation on a brain region including, but not confined to, the frontal area (§3.5). This is in line with previous intracranial studies showing thalamic involvement in both memory encoding and retrieval and its association with frontal gamma [12,51]. Several lines of research identify gamma activity as a correlate of memory irrespective of thalamic involvement [40]. Consistently, we observed a gamma-hit rate positive correlation under both tTIS and carrier-only stimulation and a positive association between gamma and d′ in the carrier-only condition. An exploratory analysis stratifying by valence suggests the two protocols may nonetheless capture different mechanisms: under tTIS the association was driven by neutral and positive images, under carrier-only stimulation by negative images. Since neutral and negative stimuli engage different encoding networks [52], further research should explore whether thalamus-targeted tTIS may preferentially modulate one of these pathways. The physiological effects of kHz carrier-only stimulation are themselves an open question [53], so the associations observed under carrier-only stimulation should be interpreted with caution.

Given the thalamus’s role in arousal regulation [1,5,6,16], the gamma increase might have been expected to be associated with enhanced vigilance. Psychomotor vigilance, however, showed no improvement attributable to stimulation: the lower lapse probability under tTIS did not survive adjustment for the first-assessment baseline, and vigilance improved from the first to the second cognitive evaluation under both protocols (Supplementary Table S6). This may reflect the restorative effect of the nap, which left a rested young cohort little room for further gains, or an effect specific to the thalamic contribution to memory retrieval rather than to arousal in general, as the thalamic retrieval signal of Staudigl et al. [12] would predict. Future investigations should aim at separating these accounts.

The broader significance of these results lies in their frequency- and state-dependence. The same montages produced spindle enhancement at a 10 Hz difference frequency during NREM sleep and a frontal gamma increase at a 50 Hz difference frequency during wakefulness, showing that the consequence of stimulation depends jointly on the imposed rhythm and on the state of the network receiving it, not on the target alone. That joint dependence is well documented across non-invasive techniques [54–56] and now extended to tTIS. By linking physiological changes to behavioral outcomes, these results indicate that tTIS can induce biologically plausible effects that translate into measurable cognitive benefits. We nevertheless acknowledge several limitations. Participants were stimulated both during the wake block and the preceding nap, so a carryover effect cannot in principle be excluded. This concern is mitigated by the absence of any stimulation-specific change in EEG during or after the first wake stimulation; no observed difference in the main outcomes when comparing participants who received tTIS or carrier-only stimulation during REM; and the absence of any relationship between the sigma increase, a measurable consequence of the NREM stimulation, and memory-related outcomes. This last analysis rests on 13 participants, a sample in which only correlations of approximately |ρ| ≥ 0.7 are detectable with 80% power.

The observed sigma-hit rate correlations peaked at ρ ≈ 0.4, so a true association, if present, would be substantially weaker than the gamma-behavior couplings observed in wake (ρ ≈ 0.6). The sigma-d′ correlations instead peaked at similar negative values, so a true association, if present, would run in the direction opposite to the effect of wake stimulation. Sleep itself may have contributed differentially across conditions, but adjusting our models for nap-related metrics left the tTIS effect unchanged and nap architecture did not differ between sessions. Finally, off-target stimulation cannot be excluded, as cortical tissue along the current paths was exposed to both the modulated field and the kHz carriers. Two observations nevertheless argue against a direct cortical origin of the frontal gamma increase. If the interference envelope were responsible, the increase should have been most prominent over the central regions where the two fields overlap most extensively; and if the kHz carriers were responsible, a similar increase should have appeared under carrier-only stimulation.

## 5. Conclusions

Bilateral thalamic tTIS at a 50 Hz difference frequency during wakefulness produced a focal frontal gamma increase that outlasted the stimulation, an increase in recognition hit rate with a shift toward a neutral response criterion, and discrimination gains that scaled with the individual gamma response. Together with the spindle enhancement produced by the same montages at a 10 Hz difference frequency during sleep, this indicates that tTIS can engage the human thalamocortical system in a frequency- and state-dependent way, with potential clinical relevance for patients affected by thalamocortical dysfunctions.

## Data Availability

The data underlying this article will be shared on reasonable request to the corresponding authors.

## CRediT authorship contribution statement

Simone Bruno: Conceptualization, Data curation, Formal analysis, Investigation, Methodology, Visualization, Writing – original draft. Beril Mat: Conceptualization, Data curation, Investigation. Erin L. Schaeffer: Methodology, Software. Ido Haber: Methodology, Software. Zhiwei Fan: Methodology, Software. Sean P. Prahl: Data curation, Investigation. Mackenzie R. Wilcox: Data curation, Investigation. Emma Strainis: Data curation, Investigation. Tariq Alauddin: Data curation, Investigation. Richard F. Smith: Data curation, Investigation. Giulietta Vigueras-Borrego: Data curation, Investigation. Javeria Azam: Data curation, Investigation. Stephanie G. Jones: Conceptualization, Supervision. Larissa Albantakis: Conceptualization, Supervision, Writing – review & editing. Chiara Cirelli: Conceptualization, Funding acquisition, Supervision. Melanie Boly: Conceptualization, Supervision, Writing – review & editing. Giulio Tononi: Conceptualization, Funding acquisition, Supervision, Writing – review & editing.

## Acknowledgements

The TIBS-R investigational devices used in this project were provided by TI Solutions AG, Switzerland, as part of its Early Adopter Program (www.temporalinterference.com).

## Data and code availability

The data underlying this article will be shared on reasonable request to the corresponding authors. Customized code used to create the main figures and tables is publicly available on GitHub (sbruno3/TES-TI-thalamus-wake).

### Declaration of generative AI use

During the preparation of this work, the authors used Claude (Anthropic) for text and code editing. After using these tools, the authors reviewed and edited the content as needed and take full responsibility for the content of the published article.

