## Supplementary Material for "Thalamus-targeted temporal interference stimulation during wake elicits frontal gamma increases that track recognition memory performance in humans"

**Corresponding authors**

Simone Bruno, University of Wisconsin-Madison, Madison, Wisconsin, sbruno3@wisc.edu

Melanie Boly, University of Wisconsin-Madison, Madison, Wisconsin, boly@neurology.wisc.edu

**Supplementary Figures**

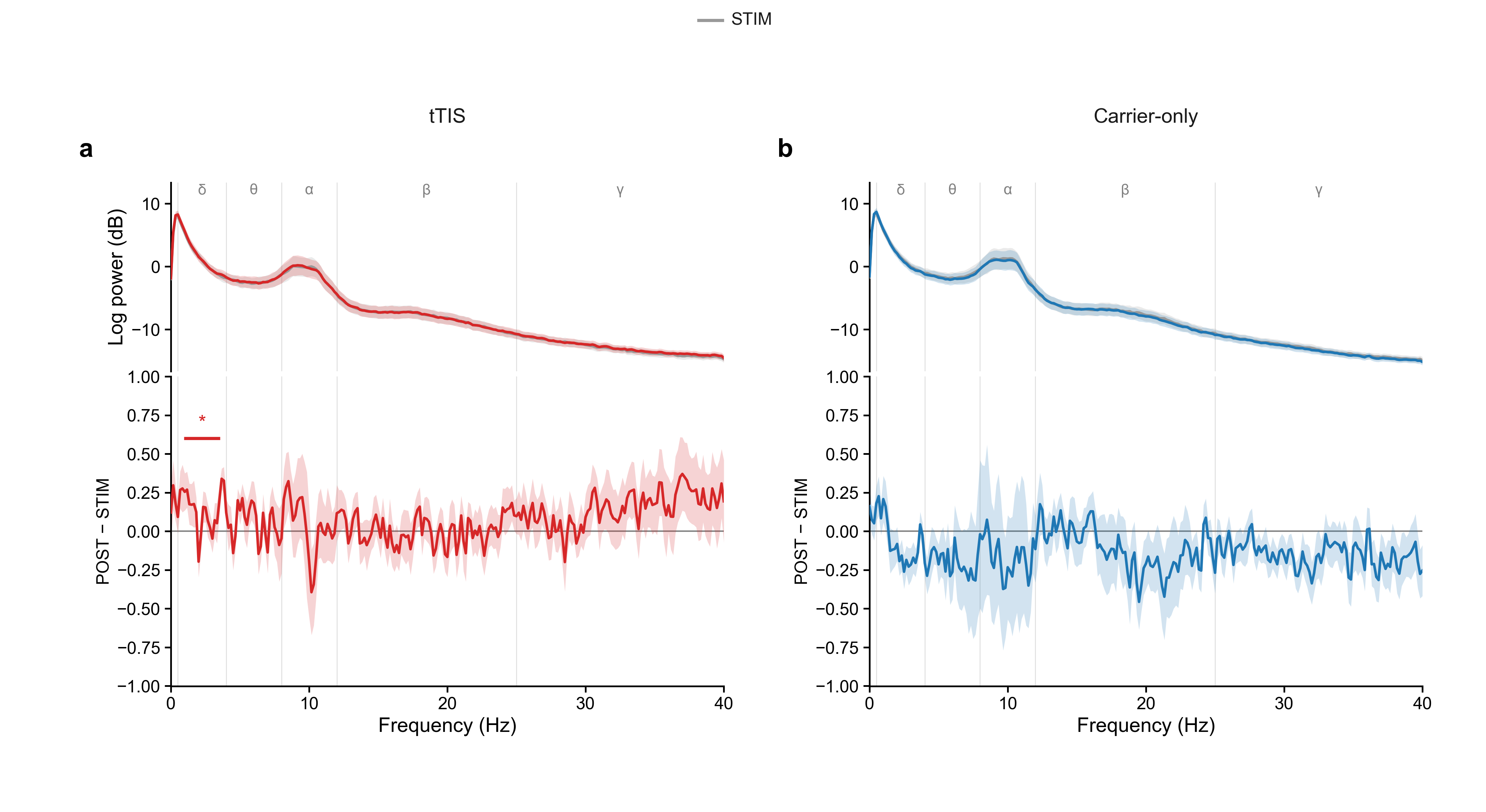

**Supplementary Figure S1. Power spectra after stimulation relative to the stimulation block.** Grand-average log power spectra (mean ± s.e.m.) for the post-stimulation block (POST) and the stimulation block (STIM), with the paired within-subject difference beneath. **a**, tTIS; **b**, carrier-only. Red bars and asterisks mark bands for which POST−STIM power change differed from zero (two-tailed Wilcoxon signed-rank, p < 0.05). Only delta increased, and only under tTIS; none of the three bands that changed during stimulation changed further after it, indicating that the spectral shift associated with stimulation persisted after it. Carrier-only stimulation changed no bands.

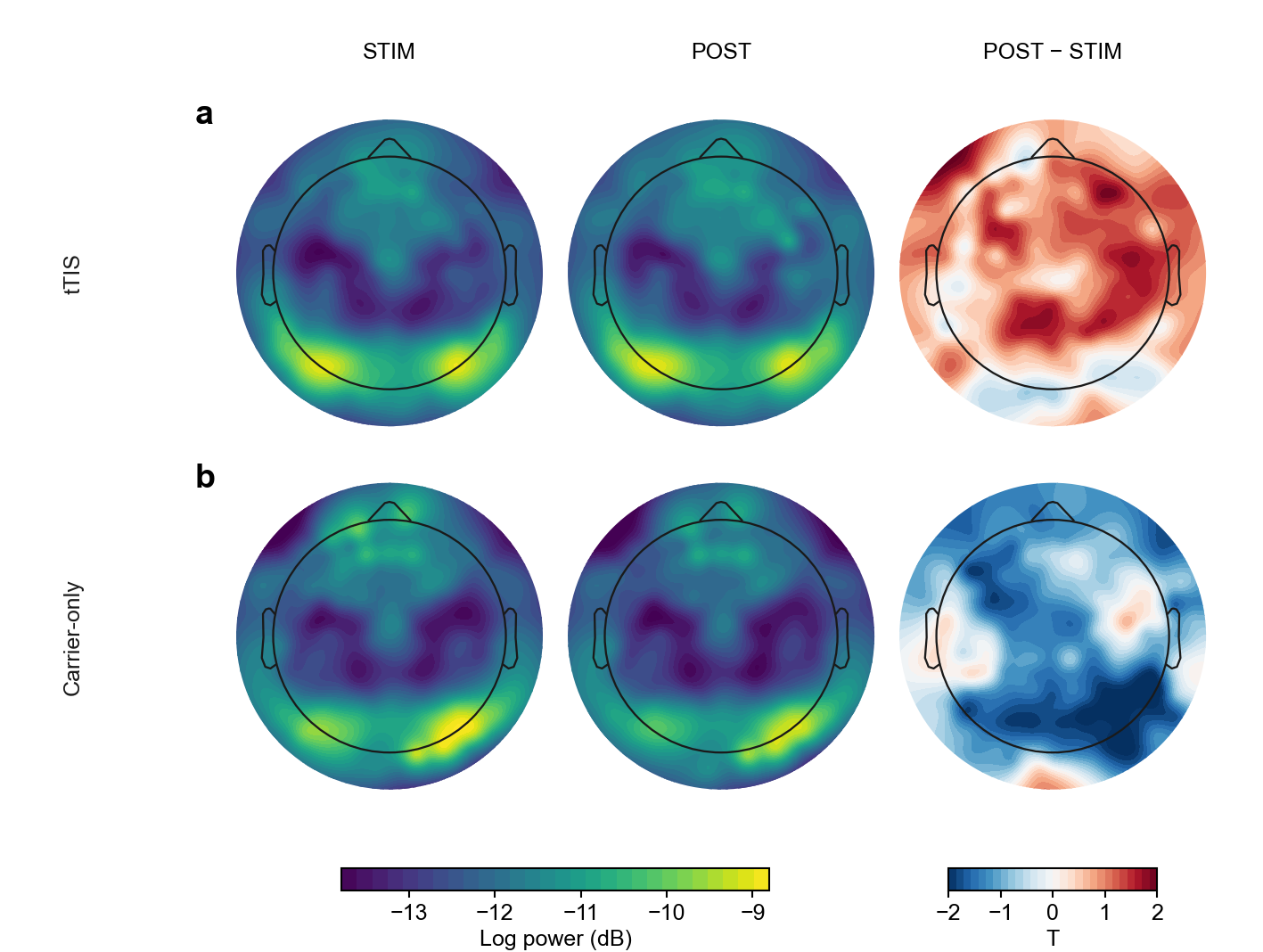

**Supplementary Figure S2. Gamma-band power, POST versus STIM.** **a**, tTIS; **b**, carrier-only. Columns, left to right: STIM and POST grand-average band power per electrode, then the per-electrode paired t statistic for POST−STIM. No electrode cluster reached significance under either protocol (non-parametric single-threshold cluster correction, two-tailed, α = 0.05, 5,000 permutations).

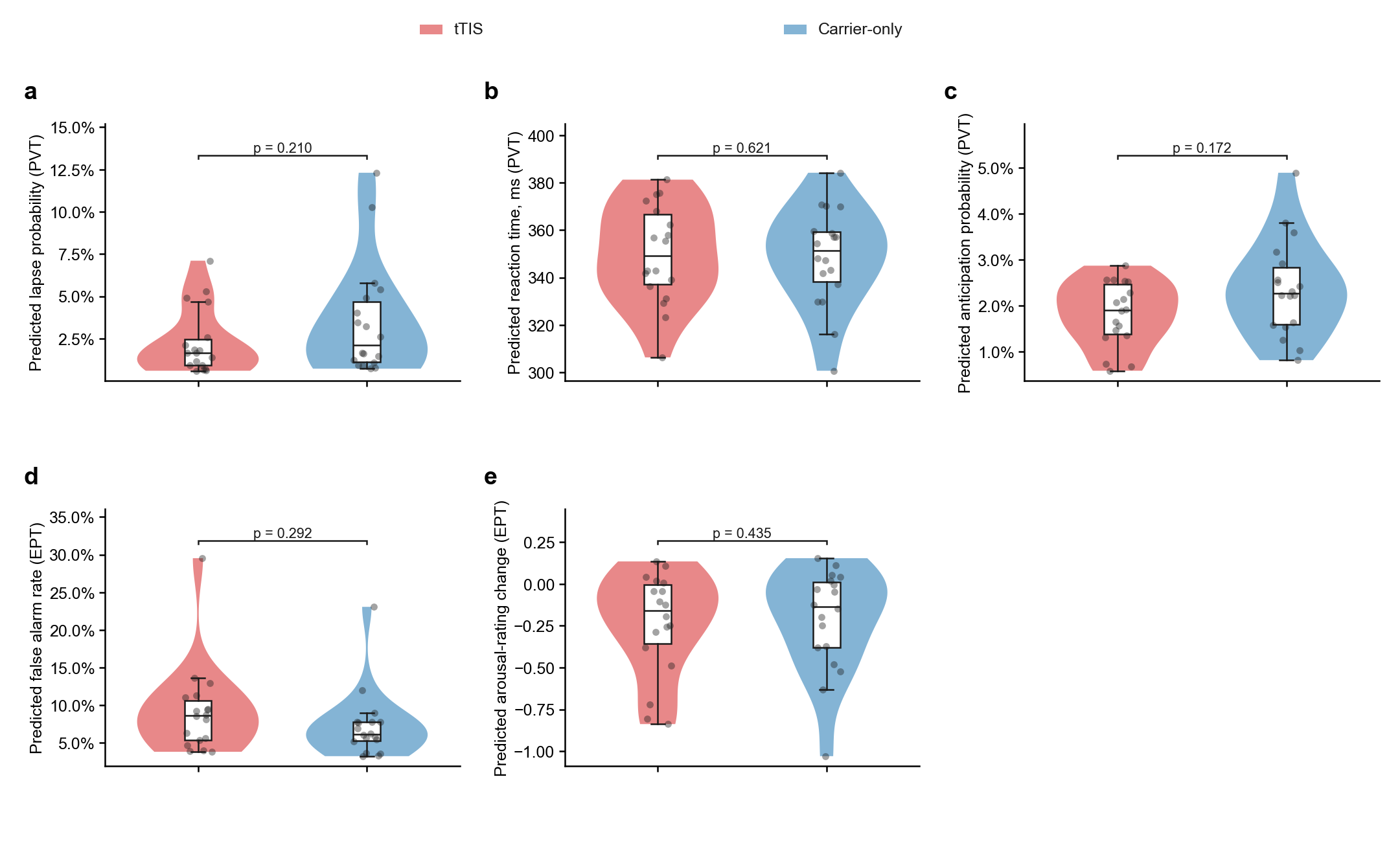

**Supplementary Figure S3. Task outcomes not affected by stimulation.** Subject-level model-predicted values, one point per participant; red, tTIS; blue, carrier-only. **a**, predicted lapse probability; **b**, predicted reaction time (ms); **c**, predicted anticipation probability; **d**, predicted false-alarm rate; **e**, predicted arousal-rating change. Each p value is the fixed effect of condition in the models including the following regressors: condition, the task covariates (trial number for the vigilance outcomes in addition to the participant's own lapse probability at the first cognitive assessment; stimulus valence and set for the recognition outcomes) plus age, sex and nap duration, with random intercepts for participant and, for the recognition task, image. Logistic models for the rates, linear for reaction time and arousal-rating change.

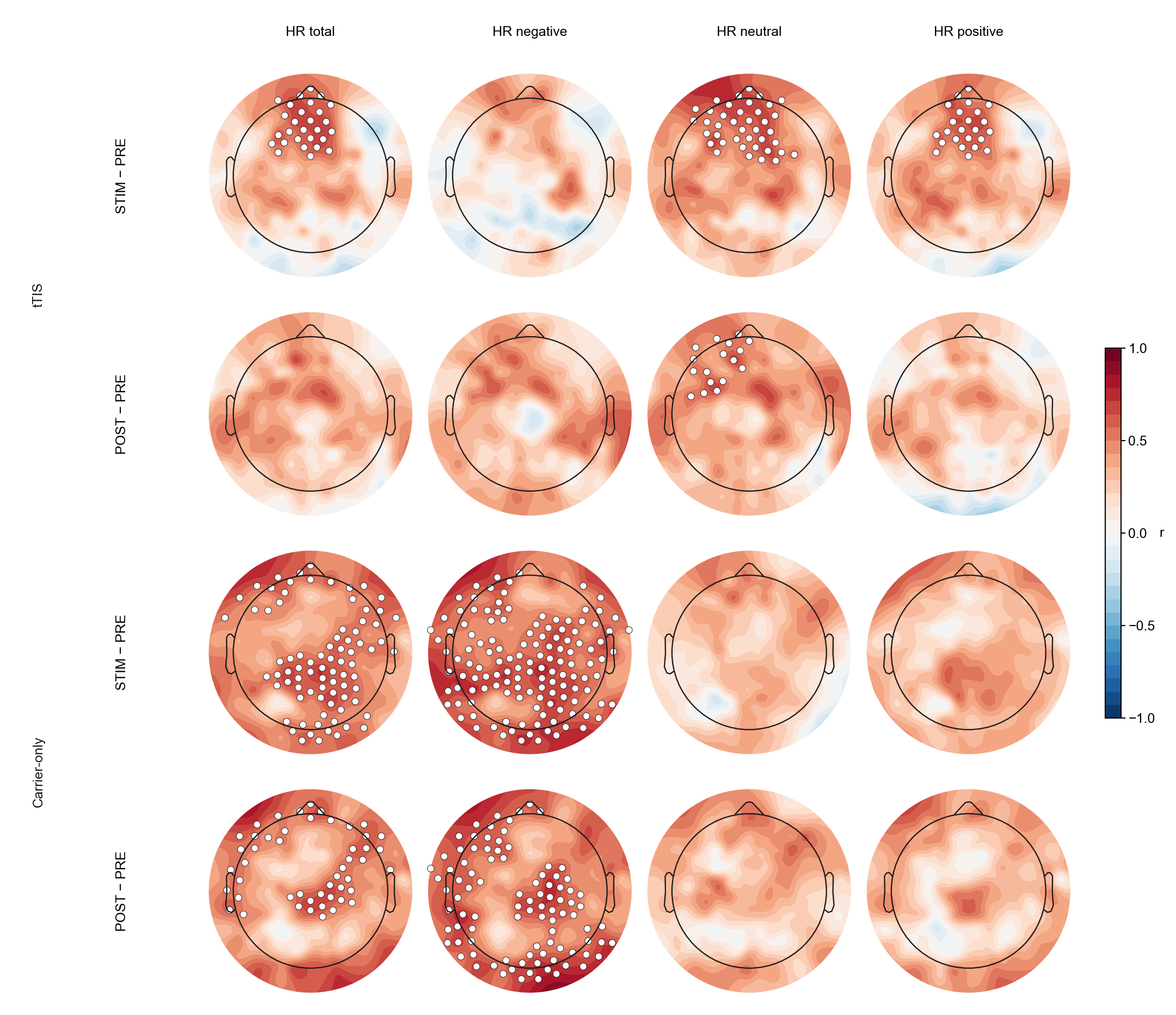

**Supplementary Figure S4.** Gamma power change and recognition hit rate under both protocols. Scalp topographies of the Spearman correlation between the gamma power change and the recognition hit rate, under tTIS (upper panels) and carrier-only stimulation (lower panels), for all trials and separately for negative, neutral and positive pictures. Top row, STIM−PRE; bottom row, POST−PRE. White discs mark electrodes surviving a non-parametric single-threshold cluster correction (two-tailed, α = 0.05, 5,000 permutations). Significant electrodes under tTIS: 28 overall, 40 neutral and 24 positive at STIM−PRE, 17 neutral at POST−PRE; under carrier-only stimulation: 82 overall and 134 negative at STIM−PRE, 49 overall and 96 negative at POST−PRE. All correlations in significant clusters are positive.

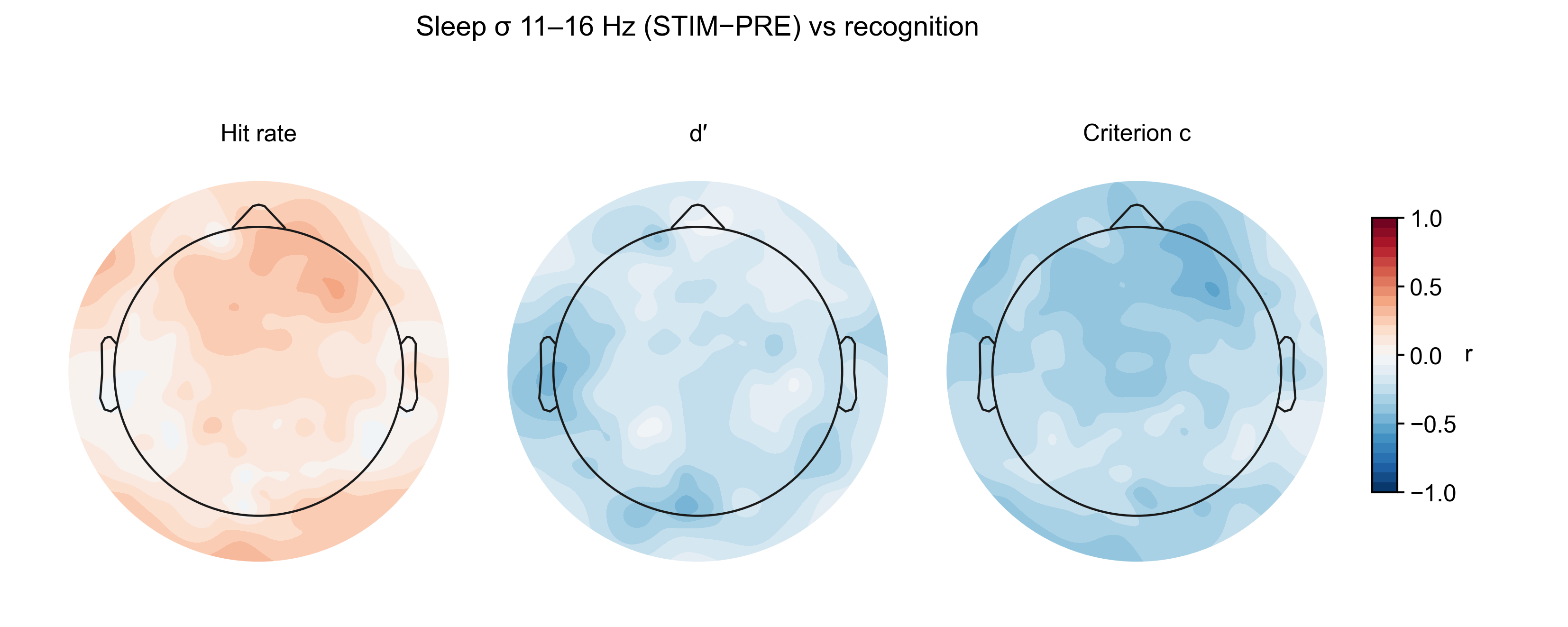

**Supplementary Figure S5. Sigma power increase during nap stimulation and recognition memory.** Scalp topographies of the Spearman correlation between the NREM sigma (11–16 Hz) STIM−PRE power change during the nap and recognition performance at the second cognitive assessment: hit rate, discrimination (d′) and response criterion c (n = 13 participants with paired nap recordings). No cluster reached significance in any map (non-parametric single-threshold cluster correction, two-tailed, α = 0.05, 5,000 permutations). The sigma increase produced by the nap stimulation therefore shows no detectable relationship with subsequent recognition performance, which argues against a sleep-mediated route to the memory difference.

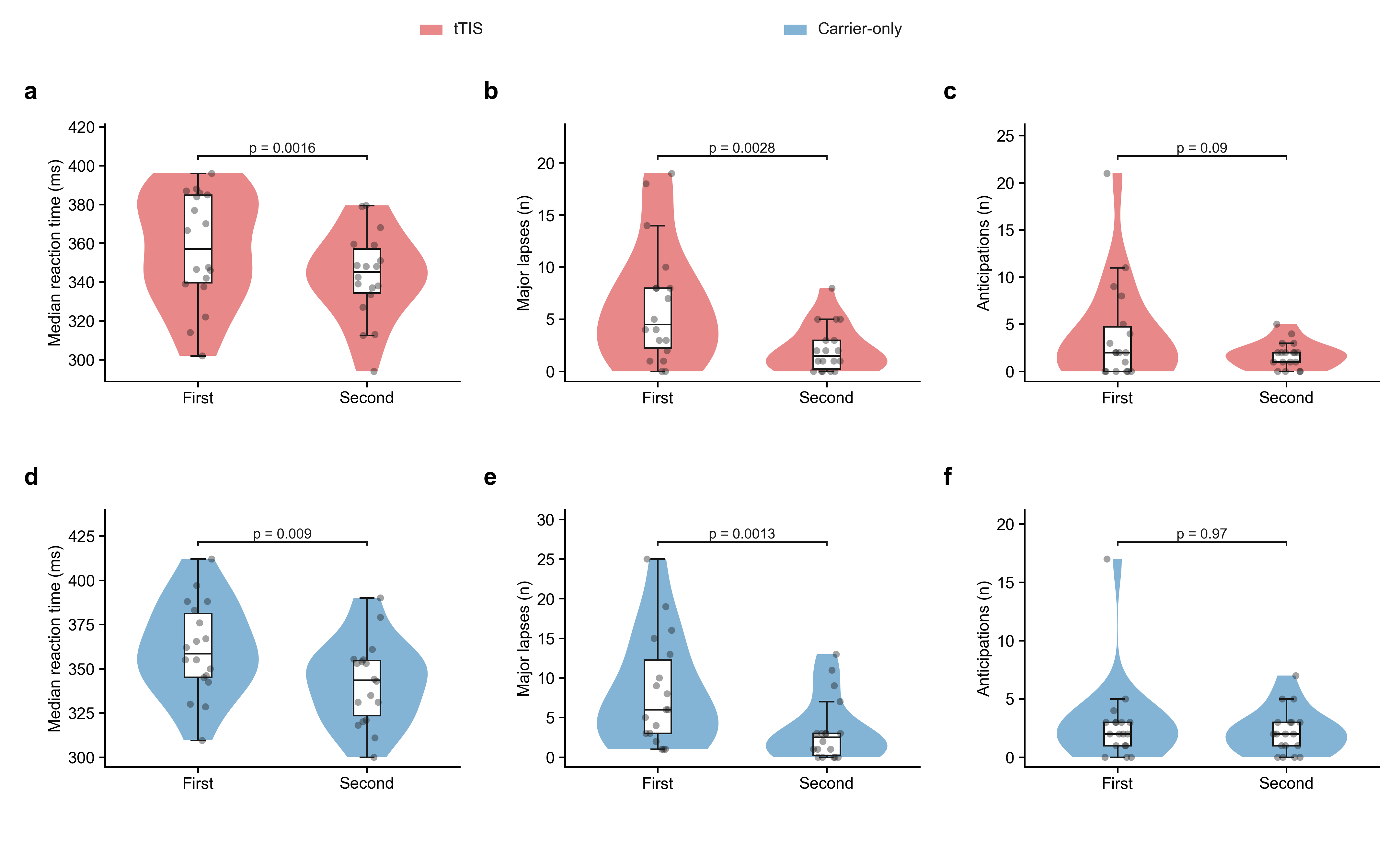

**Supplementary Figure S6. Vigilance at the first and second cognitive assessments, both protocols.** Subject-level values for the psychomotor vigilance task metrics (median reaction time, major lapses and anticipations) measured at the first and second administrations of the cognitive battery, shown as violin, box and jittered subject points (a-c, tTIS, red; d-f, carrier-only, blue). Annotated above each panel is the p value of a two-tailed paired Wilcoxon signed-rank test of the change between the two assessments within that protocol. Reaction time and major lapses improved from the first to the second assessment under both protocols; anticipations did not change under either.

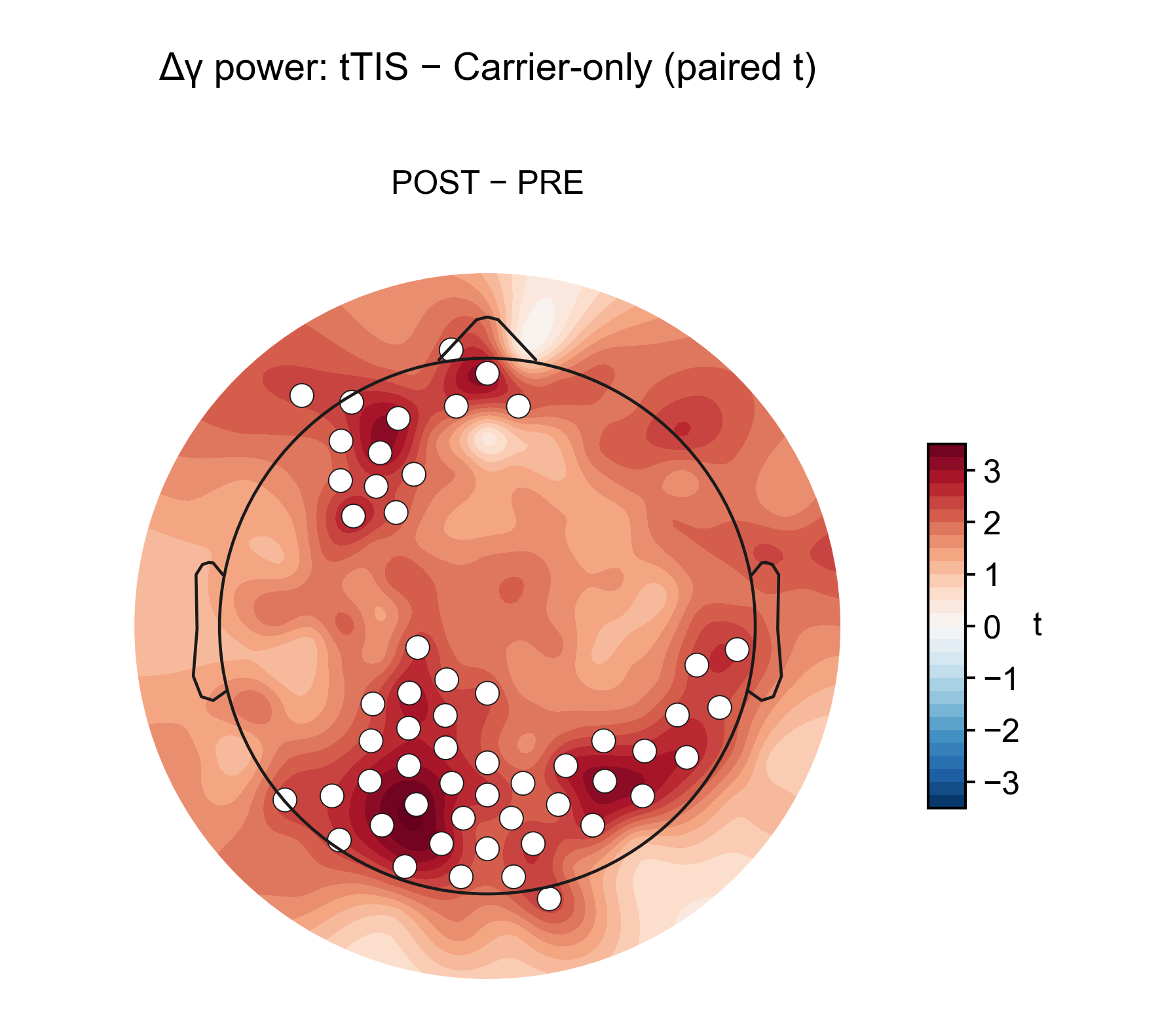

**Supplementary Figure S7.** Between-protocol gamma topography. Per-electrode paired t statistic of the between-protocol difference in the gamma power change (tTIS minus carrier-only) for POST−PRE. White discs mark electrodes belonging to clusters surviving non-parametric single-threshold cluster correction (two-tailed, α = 0.05, 5,000 permutations). At POST−PRE the contrast comprises a frontal positive cluster (14 electrodes, p = 0.040) and a posterior cluster reflecting the carrier-only occipital decrease (41 electrodes, p = 0.0064).

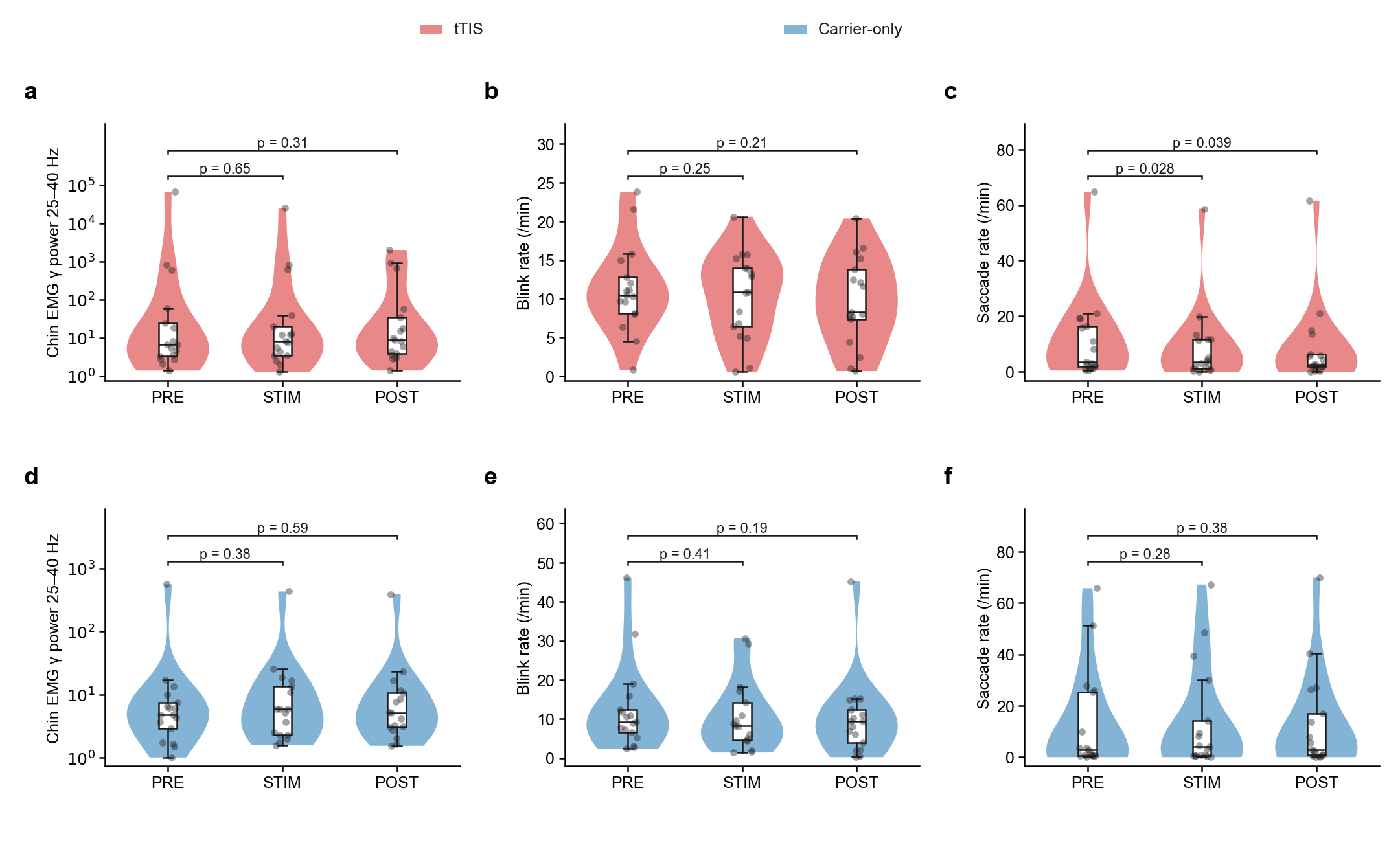

**Supplementary Figure S8.** Muscle and ocular activity during stimulation. Each panel shows violin, box and jittered subject points at each block, as in Supplementary Figure S6; brackets report the within-protocol Wilcoxon p values for STIM−PRE and POST−PRE (a-c, tTIS, red; d-f, carrier-only, blue). a, d, chin EMG power in the gamma band (25-40 Hz); b, e, blink rate; c, f, saccade rate. Chin EMG power in the gamma band and blink rate showed no difference under either condition, while saccade rate decreased under tTIS and did not change under carrier-only stimulation. Blinks were detected on each periocular EOG channel as amplitude deflections exceeding 4 robust standard deviations with a width at half height of 100-600 ms; saccades as peaks of the smoothed bipolar-EOG velocity exceeding 6 robust standard deviations outside blink windows, with detections closer than 150 ms merged. The robust standard deviation was computed, separately for each recording and each trace (EOG amplitude for blinks, smoothed EOG velocity for saccades), as 1.4826 × the median absolute deviation from the median of the trace across all usable samples. This estimate equals the standard deviation for Gaussian data while remaining insensitive to the events being detected. Rates are events per minute of usable signal.

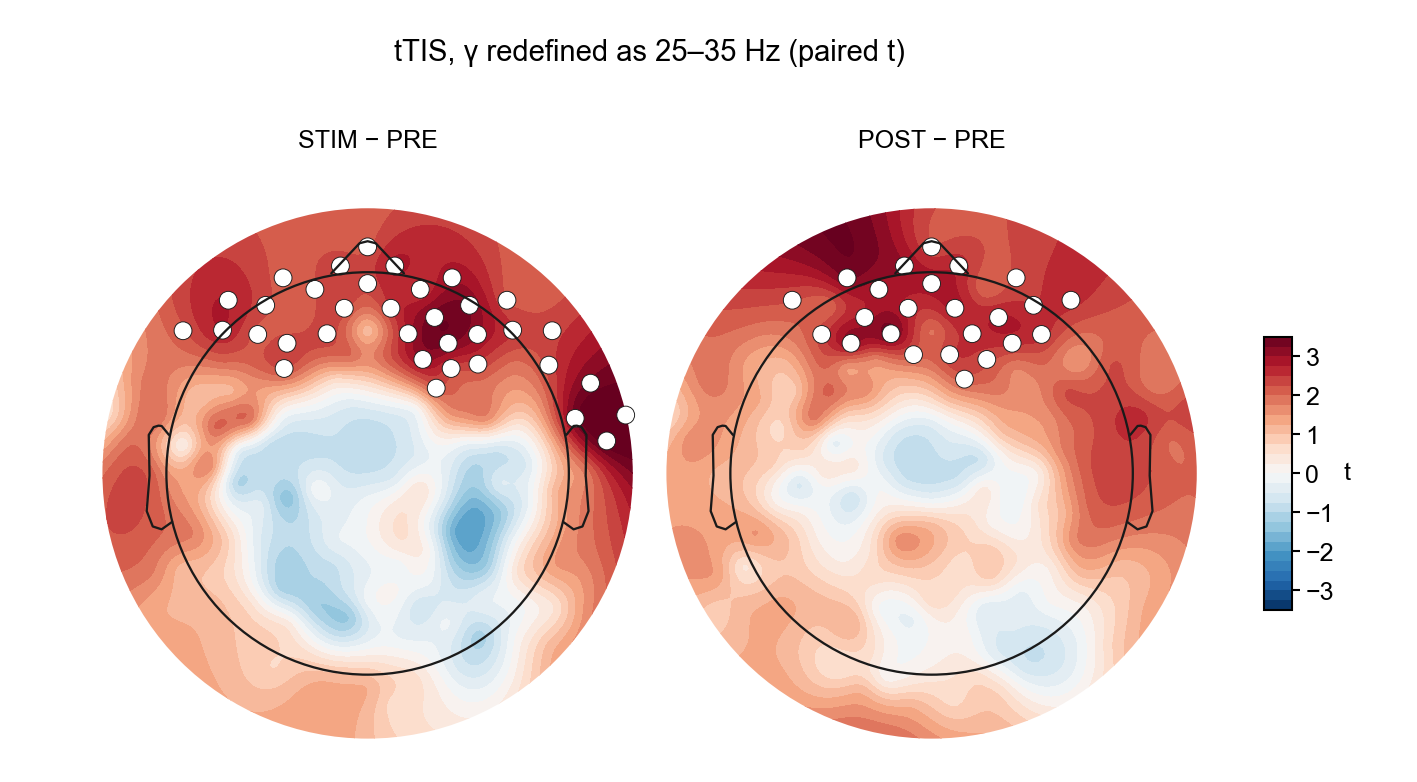

**Supplementary Figure S9.** Robustness of the frontal gamma clusters to a band-edge control. Per-electrode cluster analysis of the tTIS gamma change with gamma redefined as 25-35 Hz, excluding the filter transition band, for STIM−PRE and POST−PRE: the frontal tTIS clusters persist (35 electrodes, p = 0.0070, and 24 electrodes, p = 0.012). White discs mark electrodes in clusters surviving non-parametric single-threshold cluster correction (two-tailed, α = 0.05, 5,000 permutations).

**Supplementary Tables**

**Supplementary Table S1.** Whole-scalp band-power change after stimulation relative to the stimulation window (POST−STIM). Values are the median ± interquartile range of the within-subject difference in whole-scalp band power (µV²/Hz); p from a paired Wilcoxon signed-rank test.

|  | **tTIS** | | **Carrier-only** | |
| --- | --- | --- | --- | --- |
| **Band** | **POST−STIM** | **p** | **POST−STIM** | **p** |
| delta | 0.060 ± 0.24 | 0.044* | 0.0096 ± 0.26 | 0.59 |
| theta | 0.0094 ± 0.041 | 0.29 | −0.0032 ± 0.082 | 0.43 |
| alpha | −0.0025 ± 0.19 | 0.69 | −0.0098 ± 0.19 | 0.72 |
| beta | −0.0014 ± 0.018 | 0.55 | 0.00014 ± 0.018 | 0.83 |
| gamma | −0.000077 ± 0.010 | 0.52 | −0.0024 ± 0.0063 | 0.15 |

Significance code: * p<0.05

**Supplementary Table S2.** Between-protocol comparison of the whole-scalp band-power changes. For each participant, the power change under tTIS minus the change under carrier-only stimulation was computed for each contrast; values are the median ± interquartile range of this between-protocol difference (µV²/Hz); p from a two-tailed paired Wilcoxon signed-rank test.

|  | **tTIS − Carrier-only** | | | |
| --- | --- | --- | --- | --- |
| **Band** | **STIM−PRE** | **p** | **POST−PRE** | **p** |
| delta | 0.0030 ± 0.25 | 0.65 | 0.030 ± 0.29 | 0.18 |
| theta | 0.020 ± 0.10 | 0.87 | 0.0019 ± 0.14 | 0.55 |
| alpha | −0.050 ± 0.56 | 0.16 | −0.070 ± 0.28 | 0.38 |
| beta | 0.00061 ± 0.033 | 0.65 | −0.0020 ± 0.023 | 0.76 |
| gamma | 0.0054 ± 0.011 | 0.084 | 0.0049 ± 0.014 | 0.011* |

Significance code: * p<0.05

**Supplementary Table S3.** Psychomotor vigilance lapses: condition effect across covariate specifications. Condition coefficient (tTIS vs. Carrier-only, log-odds) from mixed-effects logistic models of major lapses at the second cognitive assessment, each with condition, trial and a random intercept for participant. The base model adds age, sex and nap duration; every other row adds one covariate to the base model. A negative coefficient means fewer lapses under tTIS. The effect survives the slow-wave-sleep percentage, stage-at-awakening and stimulation-intensity adjustments, but is abolished by either REM-stimulation indicator (sessions with at least one protocol delivered during scored REM sleep) and by the participant’s own lapse probability at the first cognitive assessment.

| **Model** | **β (condition)** | **SE** | **p** |
| --- | --- | --- | --- |
| base: + age + sex + nap duration | −0.466 | 0.208 | 0.025* |
| + SWS% | −0.462 | 0.209 | 0.027* |
| + stage at awakening | −0.637 | 0.224 | 0.0046** |
| + stimulation intensity | −0.461 | 0.208 | 0.027* |
| + REM tTIS indicator | −0.215 | 0.255 | 0.40 |
| + REM carrier-only indicator | −0.278 | 0.263 | 0.29 |
| + first-assessment | −0.281 | 0.224 | 0.21 |

Significance code: * p<0.05; ** p<0.01

**Supplementary Table S4.** Emotional processing task: robustness of the condition effects and of the Δγ-d′ coupling across covariate specifications. Trial-level mixed-effects models, with valence, stimulus set and random intercepts for participant and image. The base model adds age, sex and nap duration, and every other row adds one covariate to the base model. Hit rate: condition coefficient (log-odds). Criterion shift: condition from the signal-detection probit model. Δγ-d′ coupling: item × Δγ × protocol coefficient from the signal-detection model extended with the scalp-mean gamma change. The REM indicators mark sessions with at least one stimulation protocol delivered during scored REM sleep. Every effect is stable across specifications.

|  | **Hit rate (condition)** | | | **Criterion shift (condition)** | | | **Δγ-d′ coupling, STIM−PRE** | | | **Δγ-d′ coupling, POST−PRE** | | |
| --- | --- | --- | --- | --- | --- | --- | --- | --- | --- | --- | --- | --- |
| **Model** | **β** | **SE** | **p** | **β** | **SE** | **p** | **β** | **SE** | **p** | **β** | **SE** | **p** |
| base: + age + sex + nap duration | 0.419 | 0.138 | 0.0024** | 0.177 | 0.059 | 0.0027** | 49.3 | 16.8 | 0.0034** | 33.6 | 11.6 | 0.0037** |
| + SWS% | 0.390 | 0.141 | 0.0059** | 0.173 | 0.061 | 0.0047** | 49.3 | 16.8 | 0.0034** | 33.7 | 11.6 | 0.0037** |
| + stage at awakening | 0.369 | 0.157 | 0.019* | 0.146 | 0.064 | 0.023* | 48.6 | 17.2 | 0.0047** | 33.1 | 11.7 | 0.0048** |
| + stimulation intensity | 0.414 | 0.138 | 0.0028** | 0.177 | 0.059 | 0.0028** | 50.0 | 16.9 | 0.003** | 33.9 | 11.6 | 0.0034** |
| + REM tTIS indicator | 0.509 | 0.183 | 0.0054** | 0.215 | 0.075 | 0.0043** | 49.7 | 16.9 | 0.0032** | 33.6 | 11.6 | 0.0037** |
| + REM carrier-only indicator | 0.519 | 0.170 | 0.0022** | 0.188 | 0.072 | 0.0093** | 49.3 | 16.8 | 0.0034** | 34.0 | 11.6 | 0.0033** |

Significance code: * p<0.05; ** p<0.01

**Supplementary Table S5.** Nap architecture by stimulation condition. Values are median ± interquartile range across participants. P from a two-tailed paired Wilcoxon signed-rank test comparing each participant's two naps.

| **Nap parameter** | **tTIS** | **Carrier-only** | **p** |
| --- | --- | --- | --- |
| Total sleep time, min | 89.00 ± 22.50 | 86.25 ± 41.50 | 0.41 |
| Sleep efficiency, % | 86.33 ± 21.48 | 84.86 ± 30.36 | 0.50 |
| Wake after sleep onset, min | 8.46 ± 20.06 | 11.77 ± 25.50 | 0.37 |
| Awakenings, n | 6.00 ± 6.00 | 5.50 ± 5.00 | 0.44 |
| N1, % | 9.95 ± 10.91 | 12.44 ± 12.14 | 0.17 |
| N2, % | 67.72 ± 19.06 | 66.38 ± 20.30 | 0.67 |
| SWS, % | 2.66 ± 8.57 | 8.96 ± 8.99 | 0.070 |
| REM, % | 10.50 ± 13.95 | 4.39 ± 13.47 | 0.46 |
| Sleep onset latency, min | 5.12 ± 2.14 | 4.20 ± 2.56 | 0.93 |
| Arousal index, /h | 10.96 ± 12.32 | 12.11 ± 15.84 | 0.35 |

**Supplementary Table S6.** Psychomotor vigilance performance at the first and second cognitive assessments, by protocol. Values are the median ± interquartile range across participants. p is a two-tailed paired Wilcoxon signed-rank test of the difference between the two assessments within each protocol.

| **Metric** | **First assessment** | **Second assessment** | **p (change)** |
| --- | --- | --- | --- |
| tTIS |  |  |  |
| Median reaction time (ms) | 357.00 ± 45.00 | 345.25 ± 22.62 | 0.0016** |
| Major lapses (n) | 4.50 ± 5.75 | 1.50 ± 2.75 | 0.0028** |
| Anticipations (n) | 2.00 ± 4.75 | 2.00 ± 1.00 | 0.090 |
| Carrier-only |  |  |  |
| Median reaction time (ms) | 358.50 ± 36.00 | 343.50 ± 31.25 | 0.0090** |
| Major lapses (n) | 6.00 ± 9.25 | 2.50 ± 2.75 | 0.0013** |
| Anticipations (n) | 2.00 ± 2.00 | 2.00 ± 2.00 | 0.97 |

Significance code: ** p<0.01

**Supplementary Table S7.** First wake stimulation block (1 Hz difference frequency): between-protocol comparison of the whole-scalp band-power changes. For each participant, the power change under the 1 Hz tTIS protocol minus the change under the corresponding carrier-only protocol; values are the median ± interquartile range (µV²/Hz), with p from a two-tailed paired Wilcoxon signed-rank test. No band shows a protocol-specific effect.

|  | tTIS 1 Hz − Carrier-only | | | |
| --- | --- | --- | --- | --- |
| **Band** | **STIM−PRE** | **p** | **POST−PRE** | **p** |
| delta | 0.045 ± 0.59 | 0.89 | −0.092 ± 0.65 | 0.64 |
| theta | 0.020 ± 0.20 | 0.28 | −0.0079 ± 0.25 | 0.52 |
| alpha | 0.061 ± 0.26 | 0.42 | 0.11 ± 0.59 | 0.19 |
| beta | −0.0087 ± 0.046 | 0.72 | 0.011 ± 0.086 | 0.64 |
| gamma | 0.0045 ± 0.020 | 0.14 | 0.0012 ± 0.030 | 0.30 |
